# Analyzing 712,330 genomes across populations connects blood-cell trait variants to hematopoietic lineages, natural selection, effector genes, and human diseases

**DOI:** 10.64898/2026.12.15.26370479

**Authors:** Quan Sun, Gareth Hawkes, Takafumi Ojima, Bjoernar Tuftin, Gudmar Thorleifsson, Andrew J Lee, Ming-Huei Chen, Jia Wen, Arnaud Chignon, Florian Thibord, Ken Sin Lo, Micah Hysong, Aylin Memili, Adrienne M Stilp, John Blangero, Michael H Cho, Paul S de Vries, Myriam Fornage, Daniel F Gudbjartsson, Tommy E Howard, Yann Ilboudo, Ingileif Jonsdottir, Eimear E Kenny, Joshua P Lewis, Rasika A Mathias, Braxton D Mitchell, Alanna C Morrison, Akira Narita, Stephen S Rich, Jerome I Rotter, Patrick Sulem, Nicholas L Smith, Nasa Sinnott-Armstrong, Gen Tamiya, Stefani N Thomas, Unnur Thorsteinsdottir, Masayuki Yamamoto, Lisa R Yanek, Magnus K Magnusson, Yun Li, Michael M Weedon, Yukinori Okada, Paul L Auer, Vijay G Sankaran, Andrew D Johnson, Laura M Raffield, Alexander P Reiner, Guillaume Lettre

**Affiliations:** Department of Pathology and Laboratory Medicine, University of Pennsylvania, 3501 Civic Center Blvd, Philadelphia, PA, 19104, USA; Center for Computational and Genomic Medicine, Children’s Hospital of Philadelphia, 3501 Civic Center Blvd, Philadelphia, PA, 19104, USA; Department of Biomedical and Health Informatics, Children’s Hospital of Philadelphia, 3501 Civic Center Blvd, Philadelphia, PA, 19104, USA; Clinical and Biomedical Sciences, University of Exeter, Heavitree Road, Exeter, Devon, EX1 2LU, United Kingdom; Department of Genome Informatics, Graduate School of Medicine, The University of Tokyo, Tokyo, 113-0033, Japan; Laboratory for Systems Genetics, RIKEN Center for Integrative Medical Sciences, Kanagawa, 230-0045, Japan; Tohoku Medical Megabank Organization, Tohoku University, Sendai, 980-0872, Japan; Graduate School of Medicine, Tohoku University, Sendai, 980-0872, Japan; Laboratory for Statistical Genetics, RIKEN Center for Advanced Intelligence Project, Tokyo, 103-0027, Japan; Department of Genetics, University of North Carolina at Chapel Hill, 120 Mason Farm Road, Chapel Hill, NC, 27599, USA; Amgen / deCODE genetics, Reykjavik, Iceland; Division of Hematology/Oncology and Department of Pediatric Oncology, Boston Children’s Hospital and Dana-Farber Cancer Institute, Harvard Medical School, 1 Blackfan Circle, Boston, MA, 02115, USA; Howard Hughes Medical Institute, 1 Blackfan Circle, Boston, MA, 02115, USA; Broad Institute, 415 Main Street, Cambridge, MA, 02142, USA; Population Sciences and Epidemiology Branch, Division of Intramural Research, National Heart, Lung and Blood Institute, 73 Mt. Wayte Ave., Suite #2, Framingham, MA, 01702, USA; Montreal Heart Institute, 5000 Belanger Street, Montreal, Quebec, H1T 1C8, Canada; Bordeaux Population Health Research Center, Univ. Bordeaux, INSERM, 146 rue Leo Saignat, Bordeaux, 33000, France; Department of Biostatistics, University of Washington, 4333 Brooklyn Ave NE, Seattle, WA, 98195, USA; Department of Human Genetics, College of Sciences, The University of Texas Rio Grande Valley, 1 West University Blvd, Brownsville, TX, 78520, USA; South Texas Diabetes and Obesity Institute, The University of Texas Rio Grande Valley, 1 West University Blvd, Brownsville, TX, 78520, USA; Department of Medicine, Channing Division of Network Medicine, Mass General Brigham, 181 Longwood Avenue, Boston, MA, 02115, USA; Human Genetics Center, Department of Epidemiology, University of Texas Health Science Center at Houston School of Public Health, 1930 Old Spanish Trail, Houston, TX, 77054, USA; Brown Foundation Institute of Molecular Medicine, McGovern Medical School, The University of Texas Health Science Center at Houston, 1825 Pressler Street, Houston, TX, 77030, USA; School of Engineering and Natural Sciences, University of Iceland, Reykjavik, Iceland; Faculty of Medicine, School of Health Science, University of Iceland, Reykjavik, Iceland; Institute for Genomic Health, The Icahn School of Medicine at Mount Sinai, 3 E 101 St, New York, New York, NY, 10029, USA; Department of Medicine, Endocrinology, Diabetes, And Nutrition, University of Maryland, Baltimore, 670 W. Baltimore St., Baltimore, MD, 21201, USA; Genomics and Precision Health Section, National Institute of Allergy and Infectious Diseases, 29 Lincoln Dr, Bethesda, MD, 20892, USA; Geriatric Research and Education Clinical Center, Baltimore Veterans Administration Medical Center, 10 North Greene Street, Baltimore, MD, 21201, USA; Department of Genomic Sciences, University of Virginia School of Medicine, P.O. Box 800717, Charlottesville, VA, 22908, USA; Pediatrics, The Institute for Translational Genomics and Population Sciences, The Lundquist Institute for Biomedical Innovation at Harbor-UCLA Medical Center, 1124 W. Carson Street, Torrance, CA, 90502, USA; Department of Epidemiology, School of Public Health, University of Washington, 3980 15th Ave NE, Seattle, WA, 98195, USA; Seattle Epidemiologic Research and Information Center, Office of Research & Development, Department of Veterans Affairs, 1600 S. Columbian Way, Seattle, WA, 98108, USA; Kaiser Permanente Washington Health Research Institute, Kaiser Permanente Washington, 1730 Minor Avenue, Suite 1600, Seattle, WA, 98101, USA; Computational Biology, Public Health Sciences, Fred Hutchinson Cancer Center, 1100 Fairview Ave N, Seattle, WA, 98109, USA; Translational Data Science Integrative Research Center, Fred Hutchinson Cancer Center, 1100 Fairview Ave N, Seattle, WA, 98109, USA; Genome Sciences, Medicine, University of Washington, 1705 NE Pacific St, Seattle, WA, 98195, USA; Brotman Baty Institute, Medicine, University of Washington, 1705 NE Pacific St, Seattle, WA, 98195, USA; Finnish Institute for Molecular Medicine, HiLIFE, University of Helsinki, Haartmaninkatu 8, Helsinki, 290, Finland; Laboratory Medicine and Pathology, School of Medicine, University of Minnesota, 420 Washington Ave SE, Minneapolis, MN, 55455, USA; Department of Medicine, Division of General Internal Medicine, Johns Hopkins University School of Medicine, 1830 E. Monument St., Rm 8024, Baltimore, MD, 21287, USA; Department of Genetics, of Biostatistics, University of North Carolina at Chapel Hill, 120 Mason Farm Road, Chapel Hill, NC, 27599, USA; Laboratory of Statistical Immunology, Immunology Frontier Research Center (WPI-IFReC), The University of Osaka, Suita, 565-0871, Japan; Premium Research Institute for Human Metaverse Medicine (WPI-PRIMe), The University of Osaka, Suita, 565-0871, Japan; Division of Biostatistics, Data Science Institute, Medical College of Wisconsin, 8701 Watertown Plank Road, Milwaukee, WI, 53226, USA; Department of Epidemiology, University of Washington, 3980 15th Ave NE, Seattle, WA, 98195, USA; Department of Medicine, Université de Montréal, 2900 Boulevard Edouard-Montpetit, Montreal, Quebec, H3C 3J7, Canada

**Keywords:** Whole-genome sequence (WGS), genome-wide association study (GWAS), blood-cell phenotypes, natural selection, polygenic scores, variant-to-gene

## Abstract

Blood-cell traits are clinically important and highly polygenic, yet imputation-based genome-wide association studies incompletely capture rare variants, insertion-deletions and other complex variations. Here, we conducted meta-analyses of whole-genome sequencing (WGS)-based association results for 15 hematological traits measured across five cohorts (UK Biobank [UKBB], All of Us, deCODE, TOPMed, Tohoku Medical Megabank) comprising up to 712,330 individuals from diverse genetic ancestries. We identified 10,164 genome-wide significant variant-trait pairs (P-value<5x10^-9^, 7% new). Hematological traits were enriched for spatial and temporal signals of natural selection. We created five partitioned polygenic scores from multiple blood-cell traits that capture hematopoietic lineages and show improvement in hematologic disease correlations compared to traditional single-trait polygenic scores. Analyses of aggregated rare (minor allele frequency <0.1%) coding and gene-proximal non-coding variants in the UKBB identified 409 and 50 significant coding and non-coding aggregate-trait pairs, respectively (22% new). Many of the genes identified in rare variant aggregated analyses have been previously implicated in syndromic or non-syndromic Mendelian blood cell disorders. Finally, utilizing a strategy that combines blood-cell-type-specific enhancer-to-gene links with rare variant aggregate results, we linked 396 variants located within 304 regulatory elements to 75 causal genes. Altogether these findings advance our understanding of the genomic regulation of blood cell phenotypes and hematopoiesis in health and disease.

## INTRODUCTION

Quantitative hematological traits (related to number and size of circulating red blood cells [RBC], white blood cells [WBC], and platelets) are commonly measured in clinical practice and have served as models of complex polygenic phenotypes. Estimated heritabilities range from 30%–70%, with common variants of small effect contributing most of the heritable phenotypic variation^1^. Over the past 15 years, genome-wide association studies (GWAS) have identified thousands of germline variants contributing to hematological traits in multi-ancestry populations, thereby providing insight into molecular mechanisms involved in hematopoiesis^2^ and related human diseases. As with other complex traits, the identified hematological GWAS variants are widely distributed across the genome, potentially reflecting the effects of negative selection pressure^3,4^ and the extensive connectivity of cellular networks and contexts^5^.

Whole-genome sequencing (WGS)-based association studies have been used to comprehensively interrogate rare or complex genetic variation that may be incompletely captured by conventional array-based approaches and imputation reference panels^6–9^. These results provide opportunities to improve the resolution of genetic associations and understand shared and ancestry-dependent genetic contributions. Additionally, WGS (or whole-exome sequencing [WES]) of genomic DNA derived from blood samples in population-based cohorts has facilitated the detection of acquired somatic loss-of-function variants involving commonly mutated driver genes (*DNMT3A, TET2* and *ASXL1*) responsible for clonal hematopoiesis of indeterminate potential (CHIP)^10^.

Recent estimates indicate that rare variants account for ∼20-30% of WGS-based blood-cell trait heritability, of which about 20% and 80% are attributable to coding and non-coding variants, respectively^1^. As a result of stabilizing selection, rare variants with large phenotypic effects tend to be maintained at low frequencies, and their impact can be particularly important in the tails of the trait distribution^11^. WGS- and WES-based approaches have identified rare and ultra-rare variants contributing to blood-cell traits through aggregate gene-based tests^11,12^. However, statistical power to detect rare variant associations (minor allele frequency [MAF] <0.1%) is limited and larger sample sizes are needed to discover the remaining rare variants associated with hematological traits.

Over the last decade, the international Blood-Cell Consortium (BCX) has analyzed genotyped and imputed datasets from large and well-phenotyped cohorts, and has identified thousands of genetic associations with hematological traits^13–19^. In this study (BCX3), we tested the added value of analyzing comprehensive WGS-derived small variant genotype data (single-nucleotide variants [SNV] and insertion-deletion variants [indels]) to further describe the genetic architecture of quantitative blood-cell phenotypes across the allele frequency spectrum. We identified many novel associations missed by imputation-based approaches between blood-cell traits and common and rare genetic variants. We used these WGS-based association results to confirm the influence of natural selection on blood-cell trait variation, develop partitioned polygenic scores (pPS) associated with relevant human diseases across ancestral groups, and prioritize causal variants, genes and regulatory mechanisms implicated in human hematopoiesis.

## RESULTS

### WGS-based meta-analyses identify novel variants associated with hematological traits

We performed cross-ancestry meta-analyses of WGS-based association study results for 15 hematological traits measured in five cohorts totaling up to 712,330 individuals, including 18.7% individuals of non-European genetically-inferred ancestry (**Fig. 1a** and **Tables S1-2**). The genome-wide association analyses for each trait were repeated by conditioning on variants previously reported to be associated in GWAS for the corresponding blood-cell trait^18,19^. We identified 10,164 variant-trait pairs (8,168 unique variants) at genome-wide significance (P-value<5x10^-9^): 9,113 pairs were significant in the original analyses, 3,096 of those remained significant in the conditional analyses, and 1,051 became newly significant in the conditional analyses (**Fig. 1b** and **Table S3**). We strongly replicated association results for 9,628 variant-trait pairs available in 82,757 independent All of Us (AoU) participants with available WGS data (two-tailed binomial P-value<2x10^-16^ for consistent direction of effect, including 1,187 pairs with a Bonferroni-corrected two-tailed P-value<0.05) (**Fig. 1a** and **Table S4**). Similarly, we replicated the results in the Million Veteran Program (MVP, N=584,860) imputed genotype dataset (8,081 pairs available, two-tailed binomial P-value<2x10^-16^ for consistent direction of effect, including 3,835 pairs with a Bonferroni-corrected two-tailed P-value<0.05) (**Table S5**)^20^.

**Figure 1.**
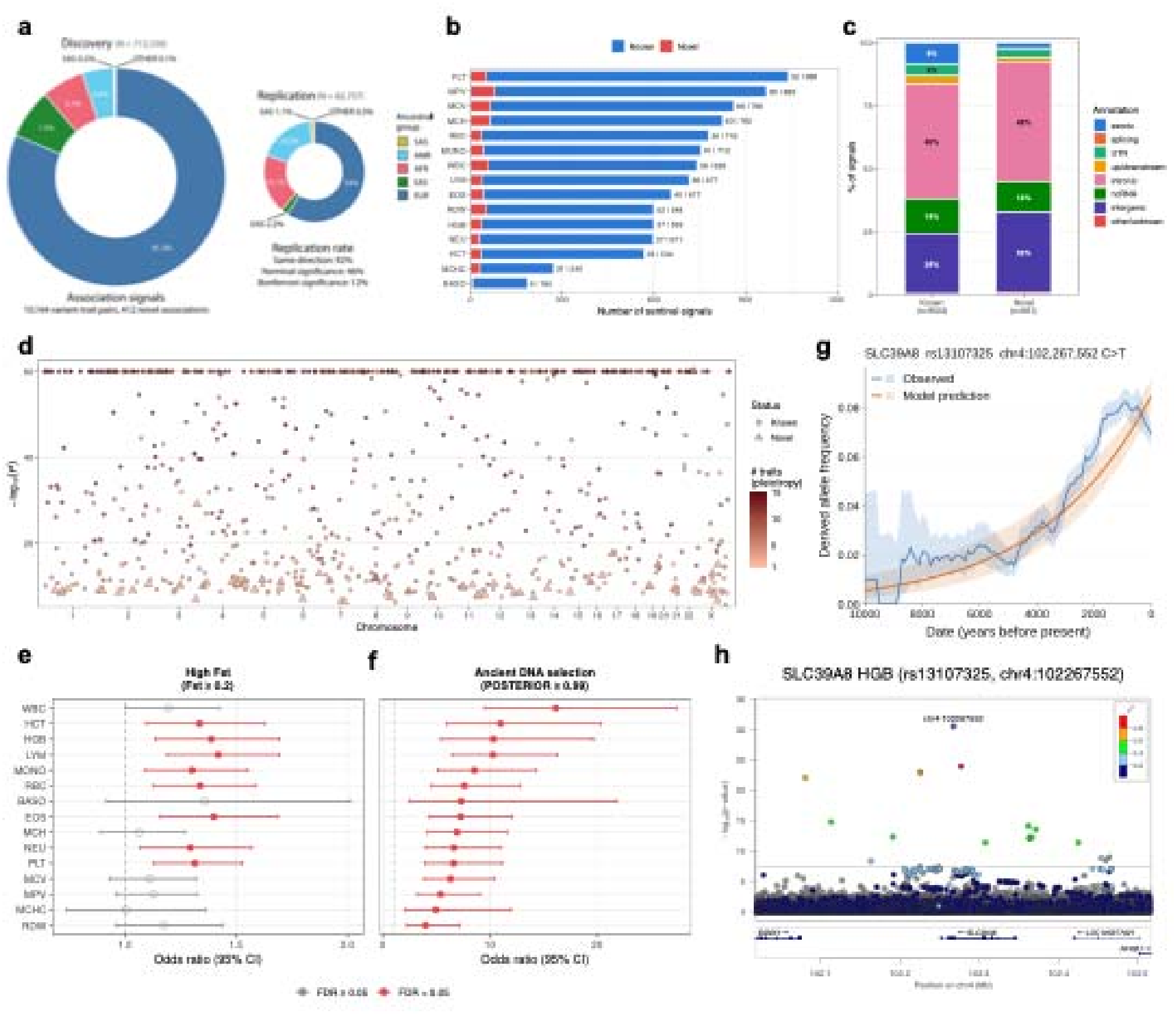
Multi-ancestry WGS-based meta-analyses identify variants associated with blood-cell traits. (**a**) Overview of ancestry decomposition in BCX3, separately for the discovery (N=712,330) and replication cohorts (N_AoU_=82,757). We included 18.7% and 41.0% non-European individuals in the BCX3 discovery and AoU replication, respectively. The number of discoveries and replication rates are also noted. Results were also replicated in the genotype-imputed MVP dataset. (**b**) Overview of signals in BCX3 for each of the 15 hematological traits. The stacked bars show numbers of defined sentinel variants, separately for known results (in blue) and novel signals (in red). Numbers are for novel and known variants of each trait. (**c**) Functional annotations of sentinel variants, separately for known and novel signals. (**d**) Manhattan plot of all the sentinel signals. The x-axis represents genome positions (hg38) and the y-axis shows -log_10_(P-value), capped at 60. Novel signals are shaped with triangles and known variants are shown as circled dots. Color indicates the number of traits associated for each signal. (**e**) Enrichment of BCX3 association signals with high Fst (Fst≥0.2) for each trait. We calculated the odds ratio (OR) and its 95% confidence interval (CI) of enrichment, compared to a null set of variants randomly selected across the genome and matching allele frequency distributions of our signals, separately for each trait, with LD proxies also considered. (**f**) Enrichment of BCX3 association signals with strong selection signature characterized by ancient DNA from West Eurasians, defined as posterior probability of selection ≥0.99. We similarly calculated OR and its 95% CI for each trait considering MAF and LD proxies. (**g**) A missense variant (rs13107325) of *SLC39A8* demonstrates significant evidence of selection based on the West Eurasian ancient DNA data. The x-axis shows years before the current date, with y-axis showing derived allele frequency. The T-allele of rs13107325 is under strong selective pressure, with allele frequency increasing from <1% 10,000 years ago to >8% in present days. (**h**) Association of rs13107325 with hemoglobin (HGB) in BCX3 meta-analysis. A locuszoom plot showing the region of interest, where rs13107325 (in purple diamond) is the lead variant associated with HGB. The color of other dots represents their LD with rs13107325, where LD information was obtained from the TOP-LD EUR population.

To identify novel loci, we required sentinel variants to be >500-kb and conditionally independent from previously known variants^18,19^, not in Open Targets credible sets for hematological traits nor in strong linkage disequilibrium (LD, *r*^2^≥0.8) with findings from recent blood-cell trait GWAS (**Methods**). Using these criteria, we found 661 novel trait-variant pairs (615 unique variants) (**Fig. 1b-d** and **Table S3**). Of these, 524 and 356 novel pairs were available to test for replication in the AoU and MVP cohorts, respectively, and showed strong evidence of replication in both cohorts (85% and 96% of the novel trait-variant pairs displayed concordant directions of effect in AoU and MVP, respectively, two-tailed binomial P-value<2x10^-16^) (**Tables S4-5**). Compared with previously identified variants, novel sentinel variants were slightly less common (mean MAF_novel_=21% vs mean MAF_known_=23%, two-tailed *t*-test P-value=7.9x10^-5^), more likely to be indels (odds ratio (OR) [95% confidence interval (CI)]=2.07 [1.73-2.46], Fisher’s exact test P-value=4.1x10^-15^) and enriched on the X chromosome (OR [95%CI] =5.10 [3.84-6.70], Fisher’s exact test P-value<2.2x10^-16^). The X-chromosome enrichment is explained by previous cross-ancestry meta-analyses of hematological traits that exclusively considered the autosomes^18^.

We annotated the novel sentinel variants using genomic and molecular quantitative trait loci (QTL) information (**Fig. 1c**, **Tables S3** and **S6**). Among the novel variants, we identified a common allele of a short tandem repeat (STR) polymorphism (rs3217488) associated with monocyte count located in a predicted regulatory element that encompasses several alternatively spliced isoforms at the 5’ end of *IKZF2*. This variant alters a highly conserved nucleotide that shows strong purifying selection across vertebrates (mammalian and vertebrate phastCons scores=0.999 and PhyloP score=8.32). *IKZF2* encodes the Helios transcription factor expressed predominantly in lymphoid cells and is a biomarker of CD4+ regulatory T cells^21^, but has been implicated in the regulation of myeloid differentiation^22^. Together, these observations suggest the possibility that the STR polymorphism may alter *IKZF2* transcript processing or isoform usage, thereby modulating IKZF2 activity in myeloid progenitors and influencing monocyte production (**Table S6**). Notably, altered splicing at the 3’ end of *IKZF2* has previously been implicated as a mechanism underlying genetic susceptibility to systemic lupus erythematosus (SLE)^23^.

A second novel variant (rs61978213) intronic to *SLC8A3* associated with higher mean platelet volume (MPV) is also a highly pleiotropic trans-pQTL variant associated with higher levels of multiple plasma proteins, including those found in platelet α-granules (e.g., PF4, CCL5, PDGFA/B, PAI-1 and CD40L) that are secreted upon platelet activation^24^. The same *SLC8A3* rs61978213-A variant allele was associated with increased platelet reactivity (P-value=2.4x10^-12^) predicted from complete blood count scattergrams^25^, and with higher platelet forward scatter distribution width^26^. *SLC8A3* encodes NCX3 (Na+/Ca^2+^ exchanger 3) that regulates platelet calcium homeostasis^27^. Intracellular Ca^2+^ is one of the central signals driving platelet activation and granule secretion. The rs61978213-A allele is also an eQTL for lower *SLC8A3* expression in whole blood^28^. Additional in silico analyses performed using single-cell RNAseq and multiome hematopoietic datasets^29,30^ showed that rs61978213 resides in an early hematopoietic regulatory element that participates in lineage-specific regulation of *SLC8A3* (**Fig. S1**). The regulatory element is accessible in HSC/MK-E hematopoietic progenitors, is occupied by GATA1 and FLI1 in primary human megakaryocytes^31^, and contains a FLI1 motif^32^ directly disrupted by the MPV-increasing rs61978213 A-allele. Together, these results suggest that the variant allele reduces *SLC8A3*/NCX3 expression resulting in altered platelet intracellular Ca^2+^ dynamics, which may affect multiple platelet characteristics including altered megakaryocyte/platelet size and morphology, and greater platelet activation/degranulation with release of granule contents without affecting circulating platelet count^33^.

### Blood-cell trait loci are enriched for signatures of natural selection

The population diversity of the BCX3 WGS meta-analyses allows the detection of population-specific variants, which may arise in different environments due to natural selection. To identify blood-cell trait-altering variants that may have been shaped by natural selection, we used two complementary strategies based on Fst (spatial approach) and ancient DNA analyses (temporal approach) (**Methods**, **Fig. S2** and **Table S7**).

We performed enrichment analysis of population differentiation, informed by Fst, for BCX3 sentinels compared to a null variant set with matched MAF while accounting for LD (**Methods**). Across the 15 traits, eight traits showed a significant enrichment (**Fig. 1e**). A large proportion of the most highly differentiated blood-cell trait-associated variants (Fst values >0.5) were located on the short arm of chromosome 1 (**Table S7**), which contains the well-characterized neutropenia-associated Duffy null variant (rs2814778) located in the *ACKR1* promoter. This variant is present at high frequencies in populations with ancestry from regions in which malaria has historically been endemic. While several of these additional high Fst variants have been previously reported as significant in cross-ancestry GWAS of WBC traits^18,20,34^, they likely represent a single association signal due to directional selection and long-range admixture. Another well-known example of a highly differentiated variant is *ADH1B* missense rs1229984 (max Fst=0.576), a variant common in East Asia associated with decreased risk of alcoholism as well as many other traits (including mean corpuscular volume [MCV] and MPV) and shown to be under selection in East Asians and Europeans^35^.

We next leveraged ancient DNA analyses from over 15,000 West Eurasian individuals to test for directional allele frequency changes over the past ∼10,000 years. All 15 hematological traits, represented by a total of 168 variants (232 trait-variant pairs), were enriched with temporal evidence (>99% posterior probability) of selection signals, with WBC showing the strongest enrichment (**Fig. 1f** and **Table S7**)^36^. Many of these blood-cell trait-associated regions are well known to be under directional or balancing selective pressure likely as a result of host-pathogen interactions and infectious disease susceptibility (*ABO*, *FUT6*, *HLA,* chr3p21.3 locus, *GATA3*, *IL18R1/IL18RAP*, *KLRC1*, *NFKB1*) or adaptation to changes in dietary patterns (*FADS1/2*, *ADH1B*, *LCT-DARS*).

As an example of strong recent selection signal missed by Fst (max Fst=0.076), *SLC39A8* encodes the ubiquitously expressed cation transporter ZIP8 that transports the essential divalent cations such as Zn^2+^, Fe^2+^, and Mn^2+^ into cells. The rs13107325-*SLC39A8* missense variant p.Ala391Thr is found almost exclusively in European populations, where it has been subject to recent directional selection (**Fig. 1f-g**) and is highly pleiotropic. For example, rs13107325 has been associated through GWAS with BMI, blood pressure, HDL cholesterol, Crohn’s disease, myopia and schizophrenia. Migration out of Africa to a colder climate in Europe and/or inferred protection from hypertension have been postulated as possible selective pressures on the European-enriched allele^37^. The ZIP8 protein has been studied primarily for its role in innate immunity, particularly in the lung, and rs13107325 is also associated with other inflammatory and immune disorders and bacterial infections. The association of the *SLC39A8* missense variant with hemoglobin (HGB) (**Fig. 1h**), hematocrit (HCT) and RBC counts lends further support to the role of zinc transporters in modulating intracellular zinc levels during terminal erythroid differentiation^38,39^.

### Associations of recurrent somatic variants

WGS of blood DNA can identify somatic variants, including variants implicated in CHIP. In the BCX3 meta-analyses, we queried a list of 15,941 recurrent somatic variants previously identified in large WGS projects^40,41^. Of 652 unique somatic variants with a MAF ≤0.05% (an upper-bound cutoff based on the MAF of the *JAK2* p.Val617Phe variant) in our dataset, we found 10 coding variants in eight genes (*ASXL1*, *DNMT3A*, *GNAS*, *GNB1*, *IDH2*, *JAK2*, *SF3B1*, *SRSF2*) that are associated with at least one hematological trait (P-value<0.05/652) (**Fig. S3** and **Table S8**). Inspection of the WGS read data for these 10 variants confirmed marked allelic imbalance, consistent with somatic mosaicism (**Fig. S4**). Most of these coding variants encode canonical somatic driver gene hotspots that occur in individuals with CHIP, clonal cytopenia of underdetermined significance and/or myeloid neoplasms^42,43^. The specific trait signatures we observed in BCX3 generally recapitulate known biology and/or clinical associations of each clone (**Fig. S3**).

One of the novel associations observed in our conditional analysis is a common missense variant of *UBA1* (rs2070169 encoding p.Arg447His; overall MAF ∼12%) significantly associated with lower MPV (**Table S3**) and suggestively associated with higher platelet count (P-value=1.5x10^-7^ in conditional analysis). *UBA1* encodes the major E1 ubiquitin-activating enzyme and is involved in hematopoietic stem cell function. Acquired loss-of-function *UBA1* somatic variants have been implicated in VEXAS syndrome, a rare and severe adult-onset autoinflammatory disorder characterized by macrocytic anemia, thrombocytopenia, bone marrow vacuolization and systemic autoinflammatory disease^44–46^. In contrast, *UBA1* p.Arg447His allele balance is entirely consistent with a constitutional germline polymorphism (**Fig. S4**). An expanded replication meta-analysis showed a nominal association of the His447 variant allele with higher platelet count (effect size (β)=0.00494, standard error (SE)=0.0021, P-value=0.017) and a directionally consistent but nonsignificant association with reduced MPV (β=−0.00531, SE=0.0050, P-value=0.285) (**Methods** and **Table S9**). These results suggest the possibility of a common *UBA1* germline variant associated with a mild platelet phenotype involving a gene previously known only to harbor rare VEXAS-associated somatic coding variants.

### Partitioned polygenic scores (pPS) capture hematopoietic lineages and disease associations

Polygenic scores (PS) are useful tools to predict the risk of diseases using information from GWAS. They are often calculated by summing the effect of associated variants on a single phenotype. However, this strategy is suboptimal for hematological traits because mature blood cells originate from common precursors, including hematopoietic stem cells. Thus, blood lineages are not independent and many genetic regulators of hematological traits are associated with phenotypes of RBC, WBC and platelets. To consider the contribution of the same loci to multiple hematological traits, we performed soft clustering of our genetic association results using Bayesian non-negative matrix factorization (bNMF) (**Methods**). The bNMF method is particularly appropriate for blood-cell traits because it enables loci to contribute to multiple clusters^47,48^. Using an established pipeline that considers common (MAF≥1%) non-HLA sentinel variants that are in linkage equilibrium (**Methods**), bNMF identified five hematological genetic clusters (**Tables S10-11**). By considering the top blood-cell traits and genes located near variants for each cluster, we defined two RBC-enriched clusters (ERY_mature, ERY_precursor), two platelet-enriched clusters (Platelet1, Platelet2) and one cluster that mostly captures WBC traits (Inflammation) (**Fig. 2a** and **Table S11**).

**Figure 2.**
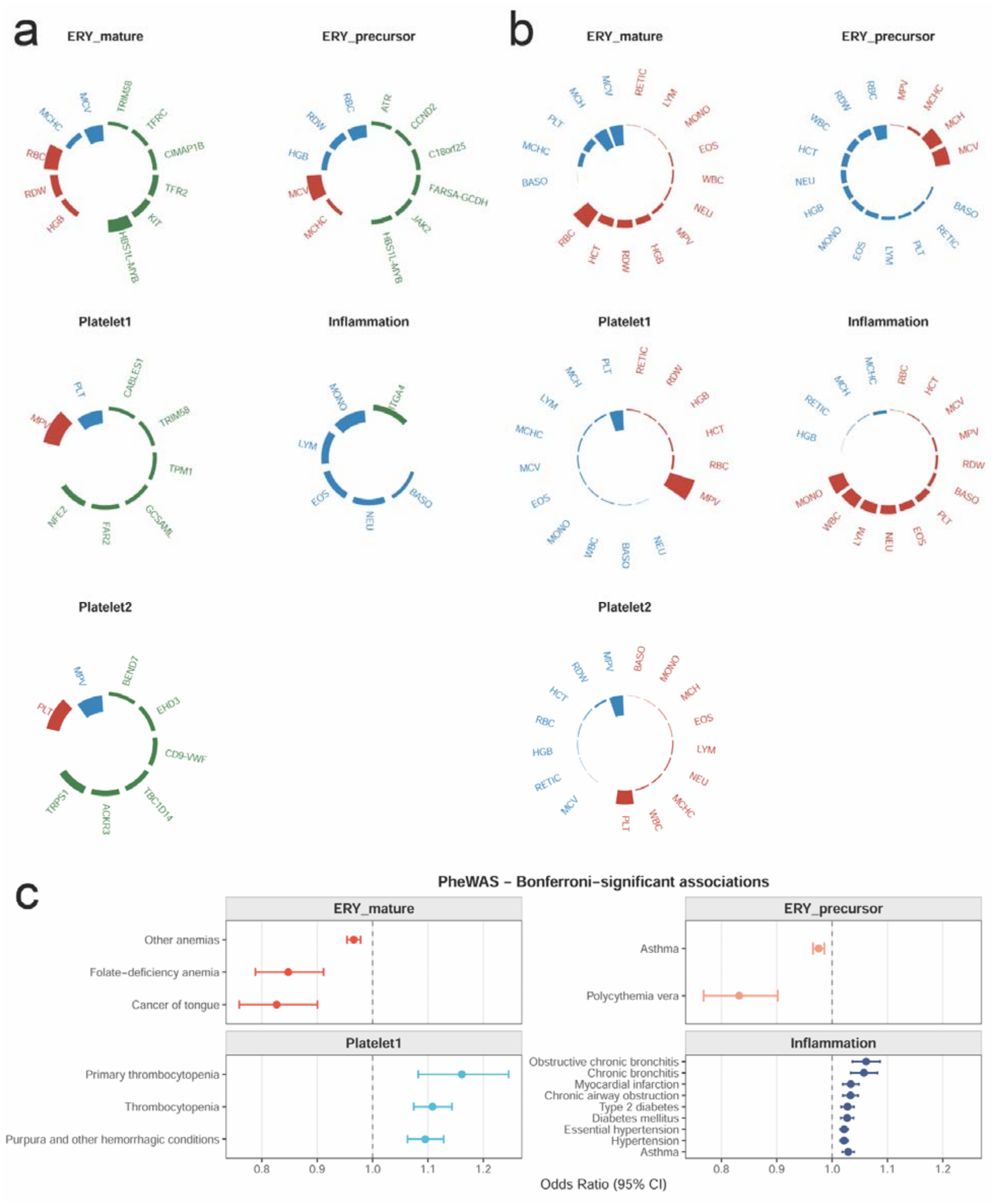
Genetic clusters of hematological traits and their associations with human diseases. (**a**) bNMF clustering of common variants associated with hematological traits identified five genetic clusters. The length of the bars corresponds to the weight determined by the bNMF method. Green bars represent loci, red bars represent traits with increased values and blue bars represent traits with decreased values. We only plotted traits or loci with bNMF weights >2. (**b**) Pearson’s correlation coefficients between pPS (red, positive; blue, negative) and normalized hematological traits in the UKBB. (**c**) Except for the Platelet2 cluster, the derived pPS for each of the remaining genetic clusters are associated with complex human diseases in the UKBB. We only plotted phenotypes that reach statistical significance after Bonferroni correction. Odds ratio (95% confidence interval (95% CI)) are per standard deviation of pPS.

We used the bNMF weights to calculate cluster-specific pPS and tested their correlation with hematological traits in the UKBB. As expected, many blood-cell phenotypes are significantly correlated with each genetic cluster, highlighting the pleiotropy of associated loci across blood-cell lineages (**Fig. 2b** and **Table S12**). We found that ERY_mature and ERY_precursor pPS were associated with increased and decreased RBC count, respectively. Platelet1 and Platelet2 pPS were associated with decreased platelet count/increased MPV and increased platelet count/decreased MPV, respectively. The Inflammation pPS was associated with increased WBC traits, including monocyte and lymphocyte counts (**Fig. 2b**). Next, we tested the associations of the pPS with disease status by phenome-wide association study (pheWAS) in the UKBB European ancestry participants. Except for the Platelet2 pPS that did not associate with any diseases after multiple testing correction, the pheWAS recapitulated many expected significant associations such as the association between ERY_mature and anemias, ERY_precursor with polycythemia vera, Platelet1 with thrombocytopenia, and Inflammation with infectious (pneumonia) and chronic inflammatory diseases such as asthma, bronchitis, myocardial infarction, type 2 diabetes and hypertension (**Fig. 2c** and **Table S13**).

In the AoU biobank, we tested the association between the pPS and 41 diseases that reached a false discovery rate (FDR) <5% in the UKBB European ancestry participants. In an independent subset of AoU (N=294,373, 45% non-EUR) that was not used in the BCX3 discovery effort, we replicated 10 pPS-disease associations (nominal two-tailed P-value<0.05, consistent direction of effect with the UKBB) (**Table S14**). Furthermore, we also performed ancestry-specific pheWAS analyses in the whole AoU cohort (to maximize the sample size of each ancestry group, we included participants also used in the BCX3 discovery meta-analyses): we found 21 diseases that were nominally associated with the corresponding pPS across at least one AoU ancestry group (**Table S14** and **Fig. S5**). This included cross-ancestry replication with anemia (ERY_mature), myeloproliferative disorder (ERY_precursor), pneumonia (Inflammation) and thrombocytopenia (Platelet1) (**Fig. S5**).

To assess the value of the pPS over traditional PS, we calculated PS for each hematological trait using genome-wide significant sentinel variants (**Methods**). In the UKBB using the same pheWAS strategy, we found 44 significant associations (FDR<5%) between diseases and a traditional single-trait PS (**Table S15**). The pheWAS results with these traditional PS were globally less specific to blood-related diseases, including many associations with hypothyroidism that were driven by genetic variants at the *SH2B3* locus. When we removed the *SH2B3* variants from the 15 traditional PS, 29/44 (66%) of the pheWAS results became non-significant (**Table S15**). The pheWAS results for the genetic pPS were not sensitive to the exclusion of the *SH2B3* locus.

### Aggregates of rare coding and non-coding variants associate with hematological traits

Using the UKBB European-ancestry participants, we analyzed aggregates of rare (MAF<0.1%) coding and gene-proximal (promoters, UTRs) non-coding variants for their association with blood-cell traits. We adjusted all analyses for the previously described 8,168 sentinel variants (**Methods** and **Table S3**). At a statistical threshold of P-value<1x10^-8^ to account for the number of tests and variant masks, we identified 409 coding and 50 non-coding independent aggregate-trait associations (**Table S16**). In the East Asian TMM cohort (N_max_=48,709) (**Methods**), we replicated 80 of the 277 tested coding aggregate-trait pairs at nominal significance (P-value <0.05), of which 13 reached Bonferroni-corrected significance (**Table S17** and **Fig. S6**). Examining RNA expression of these rare-variant aggregate protein-coding genes in the context of human hematopoiesis using single-cell multiomic data^49,50^ (**Fig. 3a**) revealed a significant overlap between rare-variant aggregates and their relevant cellular states (permutation test, P-value=0.015) (**Fig. 3b-c** and **Table S18**).

**Figure 3.**
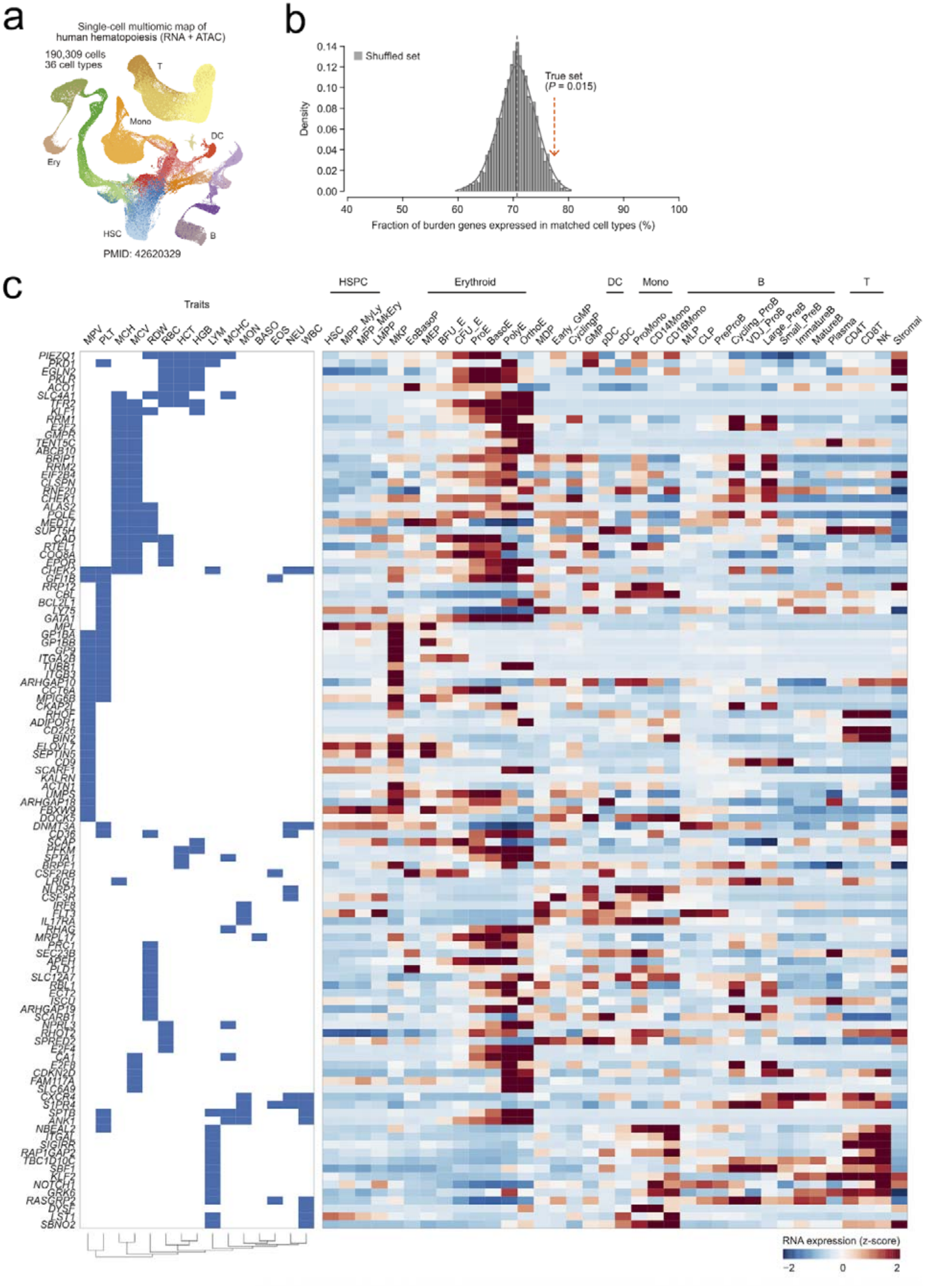
Evaluating the expression of genes identified through rare-variant aggregate analyses. (**a**) Uniform manifold approximation and projection (UMAP) showing the paired RNA and ATAC profiles of 190,309 cells across 36 cell-types representing native human hematopoiesis. (**b**) Density histograms showing the number of rare-variant aggregate genes expressed in their corresponding cell-type (in a red dashed arrow), compared to the distribution obtained from randomly sampled gene sets drawn from all genes expressed during hematopoietic differentiation. Statistical significance was empirically assessed based on 10,000 iterations. Expressed genes were defined as genes with scRNA-seq reads detected in >10% of cells within the corresponding cell-type. (**c**) Heatmap showing z-transformed expression of target genes across stages of hematopoietic development, along with hematological phenotypes associated with the corresponding rare-variant aggregates. Ubiquitously expressed genes (i.e. genes expressed in >30 cell-types) were removed for simplicity.

Many (56%) of the non-coding aggregates were annotated as pseudogenes or long non-coding RNA, but also overlapped non-coding regions of protein-coding genes, indicating the potential regulatory effects on their expression (**Table S16**). We identified four genes that have both a burden of coding and non-coding variants: *MPL* (platelet count), *HBB* and *SLC4A1* (RBC traits), and *IRF8* (monocyte count) (**Table S16**). Although rare coding variants in the UKBB WES dataset were tested previously^12,51^, our WGS analysis revealed 53 (13%) novel aggregates of rare coding variants associated with hematological traits (**Table S16**). Furthermore, our WGS analysis identified 50 novel non-coding aggregate-trait pairs by extending the association analyses beyond coding sequences (**Table S16**). The burden effect sizes of aggregates of rare coding and proximal variants were inversely correlated with cumulative MAF (**Fig. 4a**). We observed the same trend for the single variants identified in our meta-analyses, with only a few common variants having large effect sizes (**Fig. 4b**). The burden effect sizes of aggregates were smaller than those of individual rare sentinel variants (MAF<0.1%) (**Fig. 4c**).

**Figure 4.**
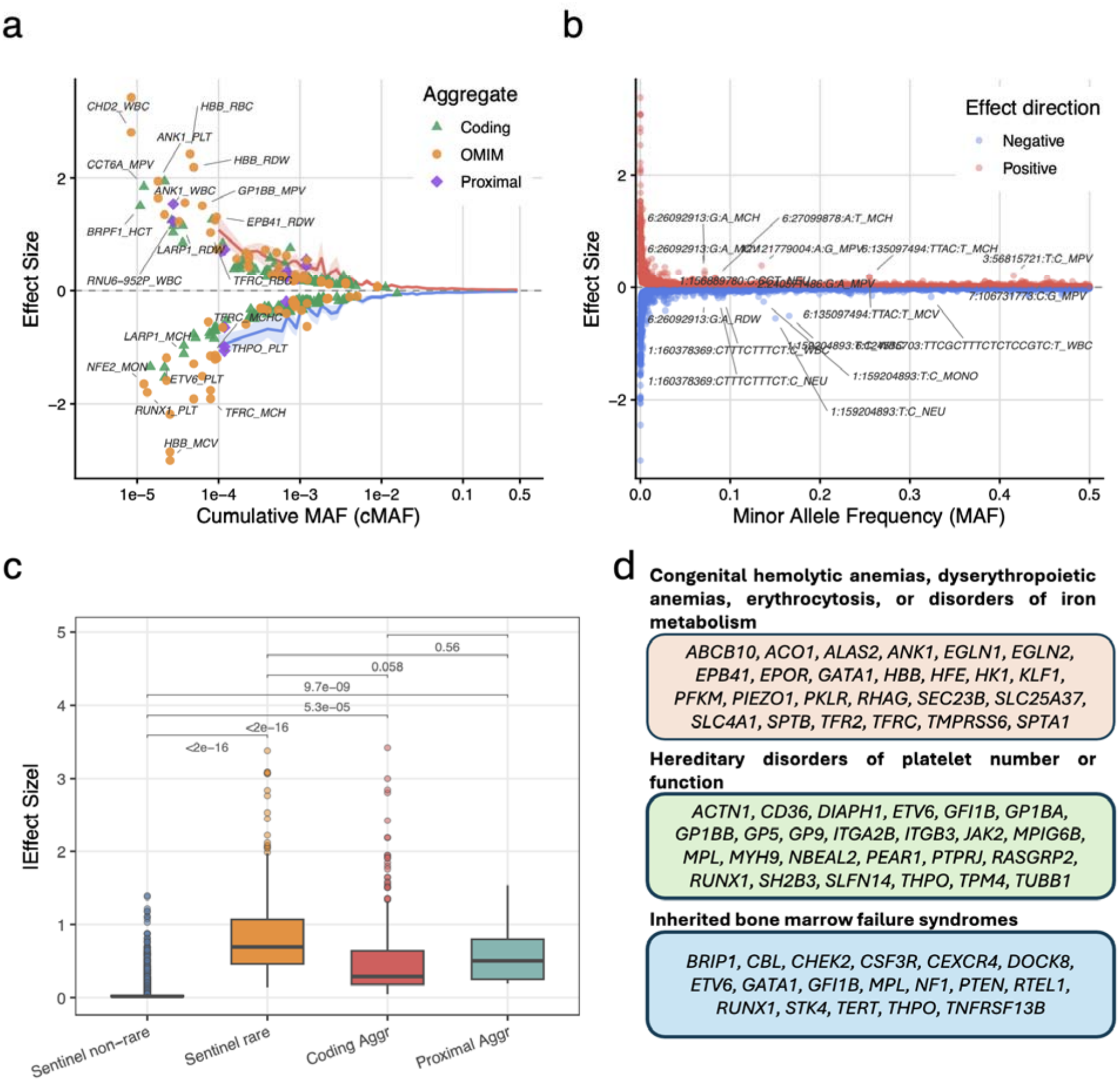
Distribution of effect sizes for genetic variation associated with blood-cell traits. The effect sizes of (**a**) rare variant aggregates and (**b**) single sentinel variants are inversely correlated with their minor allele frequency (MAF). In **a**, the *x*-axis corresponds to the cumulative MAF (cMAF) of all variants included in the burden tests. OMIM (orange circle) are rare coding variant aggregates for genes implicated in hematopoietic diseases in the Online Mendelian Inheritance in Man database. The red and blue lines correspond to the distribution of effect sizes (mean and 95% confidence intervals) for single sentinel variants. (**c**) The effect sizes of the coding and proximal aggregates are smaller than the effect sizes of the rare (MAF<0.1%) sentinel variants. Sentinel non-rare variants have MAF≥0.1%. P-values were calculated using Student’s *t*-test. (**d**) Genes implicated in blood disorders that have a significant rare variant aggregate association signal.

Previous analyses of WES/WGS datasets for other human traits have shown that rare and common association signals for a given phenotype often converge to the same genes^52,53^. Consistently, we observed that the rare variant aggregates implicated many genes already prioritized by common variant-focused blood-cell trait GWAS (*e.g. SH2B3*, *HFE*, *TMPRSS6*). The median distance between rare variant aggregates and the closest GWAS sentinel variants is 36 kb (min: 29 bp; max: 6.5 Mb), and 49% (68%) of the aggregates are located <35 kb (<100-kb) from a GWAS variant (for the same phenotype). A similar analysis for adult height indicated that nearly all height aggregates are located <100-kb from a height-associated GWAS variant^53,54^, which may suggest that the genetic architecture of height and hematological traits is different or that variant discovery for blood-cell traits remains incomplete.

Many of the genes identified in rare variant aggregated analyses have been previously implicated in syndromic or nonsyndromic Mendelian blood cell disorders (**Fig. 4d** and **Table S18**). Additionally, several of the novel rare variant aggregation signals provide additional support (orthogonal to evidence obtained through experimental models or Mendelian disorders) for the role of the corresponding gene in blood-cell production or function. For example, *TENT5C* encodes an RNA poly(A) polymerase that is frequently deleted or mutated in multiple myeloma. Post-transcriptional regulation of mRNA is important for terminal erythropoiesis and *TENT5C* is highly expressed during the late stages of erythroid lineage^55^. The association of rare coding variants of *TENT5C* with mean corpuscular hemoglobin and volume (MCH/MCV) therefore supports the role of this gene in RBC maturation. The focal adhesion adaptor protein LIMS1/PINCH1 is highly expressed in platelets and late-stage megakaryocytes^56,57^, which is consistent with the association of rare *LIMS1* coding variants with MPV. The association of rare coding variants of *ABCG5* with MPV is consistent with the association of sitosterolemia, a rare autosomal recessive disorder of lipid metabolism caused by mutations in *ABCG5/ABCG8* and characterized by macrothrombocytopenia^58^.

### Cell-type regulatory elements connect non-coding variants to effector genes

Although many variant-to-gene prioritization strategies exist^59–62^, it remains challenging to link non-coding regulatory variants identified by association studies with causal genes. For hematological traits, we designed a strategy that combines blood cell-type-specific enhancer-to-gene links^63^ and our rare variant aggregates results. For instance, we propose to connect a hemoglobin-associated non-coding variant with a specific gene if the variant maps to an enhancer that is predicted to regulate the gene in erythroid cells and if the burden of rare coding variants in this gene is associated with hemoglobin levels. For these analyses, we considered all sentinel variants and their proxies in strong LD (*r*^2^>0.8, across any of five different continental populations)^64^. Using this strategy, we identified 573 cell-type- and phenotype-specific trios (variant-link-gene) that connected 396 unique variants located within 304 unique regulatory elements with 75 unique genes (**Table S19**). To assess these variant-to-gene connections, we leveraged the paired single-cell multiomic map of human hematopoiesis^49^ as an orthogonal means of evaluating their *cis*-regulatory relationships by examining the concordance between variant-harboring accessible elements and target gene expression across hematopoietic development. We found that 67.5% of the links identified by variant-to-gene analyses of the BCX3 data were supported by ATAC–RNA correlations passing an FDR threshold of 1%, substantially exceeding the proportion observed among all regulatory elements–gene pairs within 250 kb (40.5%, **Fig. S7**).

If we exclude the 80 trios that implicated promoters, the distance between distal enhancers and the target genes’ transcription start sites was 37±51-kb (range: 1-274-kb), and 23% of the variants did not connect with their nearest gene. Because hematological traits are implicated in many human diseases, we queried the connected variants in the Open Targets list of fine-mapped GWAS credible sets^65^. We found 40 unique variants associated with at least one non-hematological disease, providing possible effector genes and cell-types for these associations (e.g. *PKLR* and RBC with gout risk, *ITGAL* and lymphocyte with ulcerative colitis) (**Table S19).**

We selected two examples to illustrate the resolution of our variant-to-gene strategy for blood-cell traits. First, a sentinel variant (rs1344674 | chr3:141406344:A:G) associated with lymphocyte counts at the *RASA2* locus is in LD with two proxy variants (rs2871960 | chr3:141402972:A:C and rs1991431 | chr3:141414608:G:A) that overlap two enhancers connected with the *RASA2* promoter (73- and 84-kb upstream) by regulatory links found only in B and T lymphocytes (**Fig. 5a**). *RASA2* is a negative regulator of RAS signaling and its ablation by CRISPR/Cas9 enhances T cell expansion in vitro^66^. Second, somatic variants in the gene *TET2*, which codes for an enzyme that demethylates DNA, are associated with clonal hematopoiesis and hematological malignancies. Rare germline coding variants in *TET2* are associated with many blood-cell traits (**Table S16**). In our meta-analyses, we found non-coding sentinel variants near *TET2* that are associated with lymphocyte counts (rs2647239 | chr4:105296192:A:G) and platelet traits (rs4699156 | chr4:105114278:A:C). The *TET2* sentinel variants are in strong LD with several proxy variants located in enhancers that interact with the *TET2* promoter through different regulatory links (**Fig. 5b**). Our characterization of the *TET2* locus suggests how the same GWAS effector gene can influence different phenotypes through fine-tuning of its regulation by different regulatory elements and cell-type-specific enhancer-to-gene links.

**Figure 5.**
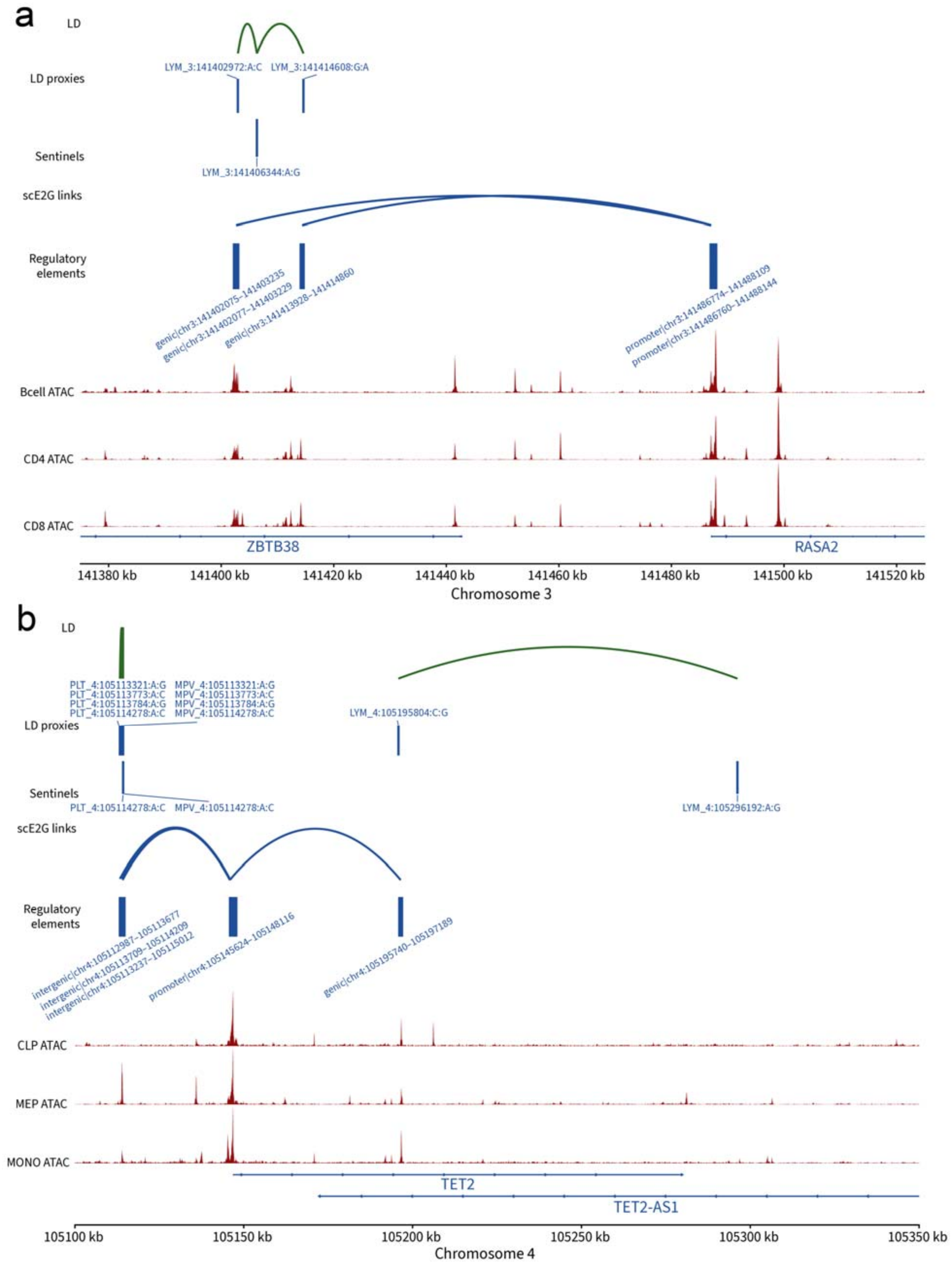
Connecting non-coding variants and causal genes implicated in the regulation of hematological traits. Green arcs represent LD (*r*^2^>0.8) between sentinel and proxy variants. Blue arcs are enhancer-to-gene predicted interaction links between regulatory elements and gene promoters. All coordinates are on build hg38. (**a**) Variant-to-gene mapping at the *RASA2* locus. One lymphocyte (LYM)-associated sentinel variant is in LD with two LD proxy variants that map to regulatory elements found in lymphocytes (ATAC: B-cell, CD4, CD8). These two elements are predicted to interact in LYM with the *RASA2* promoter located 73-84-kb upstream. (**b**) Variant-to-gene mapping at the *TET2* locus. We found a platelet/MPV association signal that overlaps a regulatory element predicted in myeloid cells to interact with the *TET2* promoter located ∼30-kb upstream. We also identified a sentinel variant associated with LYM that is in LD with a proxy variant located in a regulatory element predicted in LYM to interact with the *TET2* promoter located ∼50-kb downstream.

## DISCUSSION

In this study, we performed multi-ancestry meta-analyses of WGS-based association results for 15 blood-cell traits in up to 712,330 individuals. Despite more than a decade of GWAS efforts for these phenotypes, where most were based on genotype array and imputation, we identified 661 novel variant-trait associations that replicated well in independent AoU and MVP participants, as well as 459 rare-variant aggregate associations. Our results demonstrate where WGS adds value compared to imputation-based GWAS. Novel sentinel variants were enriched for indels and included more complex variation such as an STR polymorphism at *IKZF2*, variant classes that are often poorly captured by imputation^67^. WGS also enabled the analysis of rare non-coding variants in promoters and UTRs, where we identified four genes (*MPL*, *HBB*, *SLC4A1* and *IRF8*) that showed both coding and non-coding rare-variant burden signals, consistent with allelic series that span regulatory and protein-altering variation. These results highlight the value of WGS-based association studies that cannot be achieved by imputation- or WES-based GWAS.

By combining spatial (Fst) and temporal (ancient DNA) measures, we found that blood-cell trait loci are enriched for signatures of natural selection, consistent with the long-standing hypothesis that hematopoietic and immune traits have been shaped by pathogen exposure and dietary change^68–70^. The two approaches are complementary to each other, where *SLC39A8* rs13107325 showed strong recent directional selection in West Eurasians but little population differentiation, while highly differentiated variants at *ACKR1* reflect geographically localized adaptation outside of West Eurasia. Ancient DNA collections from other regions of the world are needed to further extend these observations.

We adapted genetic clustering using bNMF across many hematological traits to define five pPS that outperform traditional, single trait-based PS in their association with complex human diseases. Genetic clustering better captures the relationships between human traits and could significantly improve the development of more comprehensive PS for various human diseases (e.g., lipid traits for coronary artery diseases, cognitive test scores for dementia). By pheWAS, we also tested the pPS in the different ancestral groups represented in AoU. We observed replication in AoU participants of European-ancestry but also noted several pPS-disease associations that replicated in other ancestral groups. As we continue to expand the non-European-ancestry representation of our discovery genetic effort (18.7% in BCX3), the transferability and clinical relevance of PS across populations will improve.

One outstanding challenge in post-GWAS analyses is to connect non-coding causal variants with effector genes. We simplified this problem by assuming cell-autonomous effects and focusing on genes that carry rare variants associated with blood-cell traits. Using enhancer-to-gene predictions from a single-cell model, we connected variants associated with a trait to genes associated with the trait by links predicted in the relevant cell-type. While we used an orthogonal RNA-ATAC multiome dataset to support our predictions, perturbation experiments by genome editing are needed to validate our molecular hypotheses. One limitation of our strategy is that we relied on cross-ancestry LD to prioritize candidate causal variants. As new methods to fine-map variants in multiple ancestry association studies are being developed^71^, we can anticipate using fine-mapping posterior probabilities to further refine blood-cell trait enhancer-to-gene predictions.

Our study focused on SNVs and short indels, without analyzing structural variants (SVs). All WGS data analyzed here were generated with short-read sequencing, which has limited sensitivity and accuracy for SVs, especially insertions, variants in repetitive or segmentally duplicated regions, and complex rearrangements^72,73^. Given these limitations, testing associations with SVs is beyond the scope of this work. Long-read sequencing is now being applied at population scale, which yields SV catalogs that substantially exceed those from short-read sequencing data^73,74^. Future studies that combine long-read-based reference panels with large biobanks will be needed to investigate the contribution of SVs to hematological traits.

In summary, our WGS-based association analyses in more than 700,000 individuals expand the current catalog of common and rare genetic variants influencing blood-cell traits, highlight the contribution of natural selection to hematological traits, and provide a valuable resource to prioritize candidate causal genes and regulatory mechanisms of human hematopoiesis.

## METHODS

### Ethics statement

All participants provided written informed consent and the project was approved by each institution’s ethical committee. The project has also been reviewed and approved by the Ethics Committee of the Montreal Heart Institute (Project #2014-1707).

### Genetic association studies using whole-genome sequence (WGS) data

#### deCODE

##### Preparation of samples

Three different sample preparation kits were employed. TruSeq Nano from Illumina (Method A), TruSeq PCR-Free from Illumina (Method B), NEBNext Ultra™ II PCR-free from New England Biolabs (Method C). Methods A and B: In short, either 50 ng (Method A) or 1 μg (Method B) of genomic DNA, isolated from either frozen blood samples or buccal swabs, was fragmented to a mean target size of 350-450 bp using the Covaris E220 instrument. End repair, generating blunt ended fragments was performed followed by size selection using different ratios of AMPure XP magnetic purification beads. 3’-Adenylation and ligation of indexed sequencing adaptors containing a T nucleotide overhang was performed, followed either by AMPure purification alone (Method B) or purification followed by PCR enrichment (10 cycles) using appropriate primers (Method A). The quality and concentration of all sequencing libraries was assessed using either the Agilent 2100 Bioanalyzer (12-samples) or the LabChip GX (96-samples) instrument from Perkin Elmer. Sequencing libraries were diluted and stored at −20 °C. Further quality control of sequencing libraries was done by multiplexing and pooling 96 samples and sequencing each pool on an Illumina MiSeq instrument to assess optimal cluster densities, library insert size, duplication rates and library diversities. Method C: In short, 0.5-1 μg of genomic DNA was fragmented to a mean target size of 450-500 bp using a Covaris LE220plus instruments and 96-well TPX-AFA plates (Covaris Inc). End repair and A-tailing was performed in a single step followed by ligation of unique dual indexed sequencing adaptors (IDT for Illumina) and two rounds of SPRI-bead purification (0.6X) using the Hamilton STAR NGS liquid handler. Quality (concentration and insert size) of sequencing libraries was determined using the LabChip GX (96-samples) instrument (Perkin Elmer). Sequencing libraries were pooled appropriately for sequencing using Hamilton STARlet liquid handlers. All steps in the workflows described above were monitored using an in-house laboratory information management system (LIMS) with barcode tracking of all samples and reagents.

##### DNA whole genome sequencing

Paired-end sequencing-by-synthesis (SBS) was performed on Illumina sequencers, HiSeq 2000/2500, HiSeq X and NovaSeq6000 instruments, respectively. Read lengths depended on the instrument and/or sequencing kit being employed and varied from 2x101 cycles to 2x151 cycles of incorporation and imaging. Real-time analysis involved conversion of image data to base-calling in real-time. For the HiSeq instruments, the sequencing libraries were hybridized to the surface of the flowcells using the Illumina cBot™, with a single sample per lane. For the NovaSeq6000, on-board clustering was performed using appropriately pooled samples. Paired-end sequencing on the S4 flowcell (v1.0 chemistry) was performed with a read length of 2x151 cycles of incorporation and imaging, in addition to 2*8 index cycles.

##### Reference

Reference sequences used to map reads are based on the human genome assembly GRCh38 (1=, not including alternate assemblies (GCA_000001405.15_GRCh38_no_alt_analysis_set.fna on ftp.ncbi.nlm.nih.gov) in addition to sequences determined to represent common contaminants in our sequencing pipeline. These sequences are the sequences of the bacteriophage PhiX (ftp://ftp.ncbi.nlm.nih.gov/genomes/Viruses/enterobacteria_phage_phix174_sensu_lato_uid14015/NC_001422.fna), the bacteria Ralstonia Pickettii (Ralstonia_pickettii_12D_uid58859) and two sequences from the human microbiome (Coprobacillus_D7_uid32495/NZ_EQ999972.fna, Coprobacillus_D7_uid32495/NZ_EQ999922.fna).

##### Sequence alignment

The raw sequences were aligned against the reference described above with BWA version 0.7.10 mem^75^. The sequences in the BAM files were realigned around indels with GenomeAnalysisTKLite/2.3.93 using a public set of known indels and a set of indels previously discovered in the Icelandic data^76^. PCR duplicates were marked with Picard tools 1.117.

##### Filtering of BAM files

The sequencing data of each individual was organized into one BAM file per lane on the flowcell. The sequencing data generated from HiSeqX machines largely derives from single lanes while the sequencing data coming from other machines is derived from multiple lanes. BAM files created before and after the merging per individual will be referred to as BM- and AM-BAM files, respectively. A pileup using samtools BM-BAM files was performed at all sites where the sample is homozygous according to their chip genotypes. These pileups were combined for each sample and a mismatch rate was calculated as the number of bases not matching the chip genotype divided by the number of chip typed bases. BM-BAM files with mismatch rates above 2% or if they failed any of the following criteria were excluded: 1) Mean base quality 50, 2) Mean N per read >30, 3) Percent mapping quality below 20 >11, 4) Percent reads unmapped >40, 5) Percent both reads in a pair unmapped >40, 6) Percent first read in a pair unmapped >40, 7) Percent second read in a pair unmapped >40. BM-BAM files that passed all the criteria were merged into single AM-BAM files based on unique individual and sample type source combinations.

##### Sequence variant calling

AM-BAM files of 63,460 Icelandic participants were used. Duplicate samples were discarded based on sequencing yield. Only samples with a genome-wide average coverage of over 20X were considered. Joint variant calling was performed using Graphtyper^77^.

##### Association analyses

Prior to association testing, the trait values were adjusted for year of birth, age, age squared, measurement center and 20 genetic principal components. This was done separately for males and females, then combined and the values standardized using an inverse-normal transform. We used a linear mixed model implemented by BOLT-LMM^78^ on the normalized and adjusted trait values data to test variants for association under the additive model using the expected allele counts. We repeated the genome-wide association analyses after conditioning on genotypes at previously reported blood-cell trait-associated variants^18,19^. We used LD score regression to account for distribution inflation in the dataset due to cryptic relatedness and population stratification^79^. Using 1.1 million variants, we regressed the *χ*^2^ statistics from our GWAS against the LD score and used the intercepts as a correction factor.

#### UK Biobank (UKBB)

##### Whole-genome sequence data

The analysis of the UKBB WGS data for association testing has been described elsewhere^80,81^. Briefly, the WGS performed for UKBB had an average coverage of 32.5X using Illumina NovaSeq 6000 sequencing machines with 150-bp paired-end reads. The genome build used for sequencing was GRCh38: single-variant nucleotide polymorphisms and short indels were jointly called using DRAGEN 3.7.8^82^. We set any DRAGEN WGS genotype calls to missing if either the sum(LAD) < 8 (where LAD is local allele depth) per sample genotype or genotype quality (GQ) < 10 for each of the 154,430 project variant call formats (pVCFs) provided by UKBB using bcftools v.1.2^83^. After these additional quality control steps, the transmission rate of singletons, which should theoretically be exactly 0.5 (assuming that most variants are not under strong negative selection), was 0.497, compared with 0.456 as originally provided by UKBB. We subsequently dropped any variant with a missingness >10%. A multi-allele splitting procedure was applied and each variant was assigned a unique ID (CHR:BP:REF:ALT) before merging all VCFs per chromosome and indels were normalized and left aligned using bcftools based on a 1000G b38 reference available at https://ftp.1000genomes.ebi.ac.uk/vol1/ftp/technical/reference/GRCh38_reference_genome (accessed 30 March 2024). Each merged pVCF was then converted to plink (v.2.0) p(gen/var/sam) format^84^.

##### Genetic association analyses

We considered 14 phenotypes: platelet (p30080), MPV (p30100), RBC (p30010), MCV (p30040), HCT (p30030), MCH (p30050), MCHC (p30060), HGB (p30020), WBC (p30000), MONO (p30130), NEU (p30140), EOS (p30150), BASO (p30160), RDW (p30070) and LYM (p30120). Association analyses were performed for individuals with genetically-inferred European ancestry. We performed single-variant association analyses using regenie v3.3 for all variants with minor-allele-count ≥ 5, for the 15 aforementioned blood-cell traits measured in UKBB. Association analyses were corrected for age, sex, UKBB recruitment center (as a proxy for geography), 40 genetic PCs, whole-genome sequencing centre (field 32051), counter (p68), month (p55), standing height (p50), weight (p21002), alcohol use (p1558) and self-reported ethnicity (p21000). All phenotypes were rank-inverse normalised at run-time. We performed a second round of association analyses pre-residualised on the aforementioned covariates alongside genotypes for variants previously reported^18,19^. Genotypes for previously identified variants were extracted from the UKBB imputed data (field 22828). These pre-residualised phenotypes were rank-inverse-normalised at run-time.

#### All of Us Research Program (AoU)

##### Phenotypes

We performed extensive quality-control filtering on the AoU hematological trait data. The definitions, exclusion criteria and filtering steps are described in the **Supplementary Notes**.

##### Association testing

For each phenotype, we ran genome-wide association tests using regenie v3.2.4^85^ on AoU WGS data (version 7). We ran step 1 using an all chromosome genotype reduced to < 1 million SNPs by filtering AoU array data with plink as follows: plink --bfile plink/arrays --geno 0.1 --maf 0.02 --mind 0.1 --write-snplist. Covariates were cis_female, non_cis, age, PC1-10. We ran regenie with --apply-rint to do rank inverse normal transformation on the phenotypes, and --bsize 1000, otherwise default parameters. In step 2 we used the prefiltered AoU ACAF genotype. ACAF is filtered to include all variants with allele frequency (AF) > 1% OR population-specific allele count (AC) > 100, in any computed ancestry subpopulations. And additionally used plink to filter to --geno 0.1. Parameters as with step 1, except --bsize 400. We then ran step 2 again using regenie’s parameter --condition-list to perform the additional conditional on variants from Chen et al.^18^, with all variants present in the filtered ACAF genotype. Because Chen et al. did not report X-linked variants, we did not run the conditional analysis for the X-chromosome in AoU. For discovery, we used AoU samples available in the WGS version 7 dataset, and we used the new participants from the WGS version 8 as replication samples.

##### Summary stat censoring

AoU does not allow sharing statistics specifying group sizes below 20, or summary stats specifying, or allowing the deduction, of AC less than 40. All very low and very high allele frequencies were therefore censored to correspond to ref or alt AC, whichever was smaller, of 40, representing 40 or less.

#### Tohoku Medical Megabank (TMM)

##### Whole-genome sequence (WGS) data

The WGS performed for TMM had an average coverage of 30.9X using multiple sequencing platforms: Illumina NovaSeq 6000 (150PE, 151PE, 161PE), Illumina HiSeq 2500 (162PE, 259PE), Illumina HiSeq X Five (150PE), MGI DNBSeq T7 (150PE), and MGI DNBSeq G400 (150PE). The genome build used for sequencing was GRCh38: single-variant nucleotide polymorphisms and short indels were jointly called based on GATK Best Practices.

##### Quality-control (QC) steps

For QC at genotype level, we set genotype calls to missing under the following criteria: (1) genotype quality (GQ) < 20, (2) depth (DP) > 150 and GQ < 95, (3) DP < 7 or heterozygous calls had an allele balance (AB) < 0.15 for single nucleotide variants (SNVs), (4) DP < 10 or heterozygous calls had an AB < 0.2 for insertions and deletions (indels). For QC at variant level, we excluded variants under the following criteria: (1) VQSR filter, (2) missing rate > 10%, (3) P_hom_ < 1X10 ¹ or P_het_ < 1X10 ¹ in Hardy–Weinberg equilibrium test, (4) P < 1X10 ¹ in GWAS for sequencer platform without covariates using GCTA --fastGWA-mlm-binary, (5) P < 1X10 in GWAS for sex with sequencer platform covariate to screen for mapping errors that incorrectly map X chromosome reads to autosomes, (6) inconsistencies in two or more identical twin pairs, (7) inconsistencies in three or more trios. For QC at sample level, we excluded samples under the following criteria:(1) outliers from East Asian ancestry clustering based on the projection PCA with samples of 1000 Genomes Project (1KGP) Phase 3 data and outliers from Japanese population clustering based on the projection PCA of 1KGP EAS and the personal genome project Korea, (2) inconsistencies across sequencing and array platforms, (3) mapping rate <98%, (4) estimated contamination rate >3%, (5) sex is different between self-report and genetic sex, (6) sample coverage <20X or >70X, (7) missing call rate >5%, (8) outliers in metrics from bcftools stats (heterozygosity <–12 SD or >+3 SD, SNV Ti/Tv ratios outside ±4 SD, SNV counts <2.55M or > 2.75M, insertion/deletion ratios outside ±6SD, InDel counts <410K or >450K and singleton counts >10K), (9) one of identical twin pairs or duplicate samples.

##### Phenotypes

We extracted the platelet, RBC, HGB, WBC, and WBC fraction percentages from the blood count measurements, and calculated HCT, MCH, MCHC, MCV, MONO, NEU, EOS, BASO, and LYM from them.

##### Genetic association analyses

Association analyses were performed for individuals of genetically-inferred Japanese ancestry. We performed single-variant association tests on all variants with a minor allele count ≥ 20 using the STAAR pipeline^86^. Association analyses were corrected for age, sex, 10 genetic PCs, whole-genome sequencer batch, and sub-cohort batch. All phenotypes were rank-inverse normalised at run-time. We performed a second round of association analyses pre-residualised on the aforementioned covariates alongside genotypes for variants previously reported^18,19^. Genotypes for previously identified variants were extracted from sequencing genotyped data without genotype quality control to minimize missing data. These pre-residualised phenotypes were rank-inverse-normalised at run-time.

#### TOPMed

##### Whole-genome sequence (WGS) data

We performed association studies using TOPMed freeze 8 WGS data. Details on sequencing and QC are described previously^87^. Studies contributing to this analysis include Genetics of Cardiometabolic Health in the Amish (Amish), Atherosclerosis Risk in Communities (ARIC), Mount Sinai BioMe Biobank (BioMe), Coronary Artery Risk Development in Young Adults (CARDIA), Cardiovascular Health Study (CHS), Genetic Epidemiology of COPD (COPDGene), Framingham Heart Study (FHS), Genetic Studies of Atherosclerosis Risk (GeneSTAR), Hispanic Community Health Study/Study of Latinos (HCHS/SOL), Jackson Heart Study (JHS), Multi-Ethnic Study of Atherosclerosis (MESA), San Antonio Family Studies (SAFS), and Women’s Health Initiative (WHI) (**Table S1**).

##### Genetic association analyses

Following previous work from the TOPMed studies^6–8^, we included as covariates age, squared age, sex, race/ethnicity, study cohort and top 11 genotype PCs. WBC was log10-transformed prior to the analysis. For WBC and NEU, we additionally adjusted for the Duffy null variant (rs2814778) before doing the analyses. All the covariates adjustments were performed twice. Specifically, we first fitted a linear regression with the raw blood-cell counts as the outcome and all the covariates as the predictors, derived the residuals, and performed inverse-normal transformation. We then supplied the same sets of covariates to REGENIE v3.1.3 when performing association analyses as well. The reason of double covariates-adjustment was that we observed severe inflation for some traits if not doing so, a problem that has been reported before^88^. In step 1 of REGENIE null model fitting, we included a small set of variants that are on the Illumina 660W array, following our prior practices^89,90^, with LD pruning “--indep-pairwise 50 5 0.1” performed in plink^91^. In step 2, we included all the WGS variants that have passed QC. We additionally performed conditional analyses following the same protocol as described above, conditioning on all the signals from Chen et al.^18^. Because Chen et al. did not report X-linked variants, we did not run the conditional analysis for the X-chromosome in TOPMed.

### Centralized summary statistics quality-control and meta-analyses

Each participating cohort uploaded GWAS summary statistics for blood-cell counts and indices to a shared workspace. Centralized quality-control (QC) procedures were then applied using EasyQC (v23.8)^92^. We selected the TOPMed Freeze 8 WGS dataset (hg38) as the primary reference panel because WGS data offer substantially broader variant coverage than the Haplotype Reference Consortium or 1000 Genomes Project panels. Variants were harmonized across studies by confirming all markers were normalized (left-aligned), and by controlling the marker naming convention (CHR:POS:REF:ALT) with “REF” corresponding to the hg38 reference genome allele, and verified it using unambiguous single nucleotide variants. This notably allowed us to lift the ambiguity of indels with the same set of alleles at the same position (e.g. insertion chr1:1111:A:AG and deletion chr1:1111:AG:A). For the TMM cohort, we used the Northeast Asian Reference Database 2 (NARD2) panel^93^, which better reflects the genetic architecture of that population. QC steps included: (1) Inspecting allele frequencies using allele frequency difference plots comparing each cohort to the reference panel, (2) Assessing potential inflation through genomic control parameters, and (3) Evaluating analytical issues using SE–N plots generated by EasyQC. Variants with a minor allele count (MAC) < 20 were excluded from each cohort, except for All of Us, which applied a MAC < 40 threshold per its data dissemination policies. After QC, we performed meta-analysis using a fixed-effects inverse-variance weighting approach as implemented in METAL^94^.

### Identification of novel association signals for hematological traits

We designed the following strategy to identify sentinel variants among the BCX3 unconditional and conditional meta-analyses. The following steps were repeated for each phenotype to identify lead variants (P-value <5x10^-9^). First, the script BCX3_identify_leads.py was run on the unconditioned meta-analysis results to identify variants with the most significant P-values within 1 Mb regions. For all these lead variants, their conditional P-values were also retrieved. Second, the script BCX3_identify_leads.py was run again on the conditional meta-analysis results. For all of these conditional lead variants, their unconditional P-values were also retrieved. Finally, the script BCX3_classify_leads.rb was run to classify all the lead variants (unconditioned and conditioned) that were identified. The classification is based on genomic overlap, persistence of association after conditioning, and previously reported loci. In cases where a conditioned lead variant is located within a 1 Mb window of an unconditioned lead variant, these leads were paired and processed together as overlapping signals.

To define novel blood-cell trait association signals, we used the following criteria: (1) >1-Mb from a variant previously reported by the BCX Consortium^18,19^, (2) the association P-value is conditionally independent from the known BCX variants, (3) the sentinel variants have not been reported in more recent GWAS of hematological traits nor are they included in Open Targets GWAS credible sets of hematological traits (file date 20251210), and (4) the sentinel variants are not in LD (*r*^2^<0.8, based on TOPMed stratified by AFR, EUR, SAS and EAS genetic ancestry) with GWAS findings for blood-cell traits in recent studies^28,80,95–98^.

### Replication in the imputed Million Veteran Program (MVP) dataset

To assess replication in MVP, we used the gwPheWAS summary statistics publicly available on dbGaP (study accession: phs002453) for the Genetically-Inferred Ancestry analyses^20^. MVP summary statistic files containing the inverse-normalized mean values for blood-cell traits were downloaded from the dbGaP FTP site to a local server. We then matched variants within these files to BCX3 variants by rsID and phenotype (e.g., BCX MCH = MVP MCH_Mean_INT).

### Replication and meta-analysis of *UBA1* variant association with platelet traits

Replication of the X-linked *UBA1* missense variant rs2070169 (p.Arg447His) with platelet count and MPV was performed using publicly available GWAS summary statistics derived from an expanded set of cohort- and ancestry-stratified biobank sources: Pan-UK Biobank^99^, Genes & Health^100^, FinnGen Kanta^101^, BioBank Japan^102^, Taiwan Biobank^103^, and an independent multi-ancestry replication sample from AoU^104^. Pan-UKBB ancestry-stratified association results for platelet were obtained for African (AFR), Admixed American (AMR), Central/South Asian (CSA), East Asian (EAS), and Middle Eastern (MID) populations. All association estimates were harmonized to the alternate A allele of rs2070169, corresponding to the *UBA1* His447 allele and were analyzed on their reported quantitative trait scales. We combined cohort- and ancestry-specific estimates using inverse-variance-weighted fixed-effect meta-analysis (excluding the BCX3 discovery results). Between-study heterogeneity was evaluated using Cochran’s Q statistic and the I^2^ statistic.

### Selection analysis of BCX3 signals

We applied two complementary approaches, spatial and temporal, to assess the natural selection signature of our identified BCX3 signals. For the spatial approach, we calculated Nei’s fixation index (Fst), based on allele frequencies and sample sizes from gnomAD v4.1 genome sites^105^. We included nine population groups, Amish (AMI), Admixed American (AMR), African/African American (AFR), Ashkenazi Jewish (ASJ), East Asian (EAS), South Asian (SAS), European Finnish (FIN), non-Finnish European (NFE) and others/remaining (OTH). We classified variants as population differentiated as Fst ≥ 0.2. Second, for the temporal approach, we leveraged results of ancient DNA from over 15,000 West Eurasian individuals published recently from Akbari et al.^36^, which directly tested for directional allele frequency changes over the past ∼10,000 years. A total of 6,676 BCX3 sentinel variants had matched results in Akbari et al. and were used in downstream analyses. We focused on variants with strong evidence of temporal allele frequency changes, defined as posterior probability ≥ 0.99.

To systematically evaluate whether BCX3 signals were enriched with variants showing strong evidence of natural selection, we selected null sets of variants matching the MAF distribution of sentinel variants, separately for each trait. Specifically, we drew 10 null variants per sentinel signal (a 10:1 ratio) from the genome-wide aDNA selection resource, matched on MAF bins with boundaries 0.25%, 0.5%, 0.75%, 1%, 2%, 5%, 10%, 20%, 30%, 40% and 50% (11 bins in total). Within each bin, we randomly sampled without replacement, and combined all of them as a null set. Note that BCX3 sentinel variants were excluded from the null pool, and chrX was not considered as the aDNA resource did not include chrX. We then assessed the enrichment of high-Fst or high-selection both for sentinel (versus MAF-matched null) alone, and with their LD proxies considered. The LD information was taken from TOP-LD^64^ using all the four available populations, i.e., AFR, EUR, EAS and SAS. A variant was defined as an LD proxy of an index variant if it reached r^2^ ≥ 0.8 in any of the four populations.

For the enrichment testing with only sentinel (without LD proxies), we considered a variant as under selection if its Fst ≥ 0.2 (for the spatial approach) or its aDNA selection statistics POSTERIOR ≥ 0.99. We then performed Fisher’s exact test and calculated the odds ratio and its 95% confidence interval. For the enrichment testing with LD proxies, we considered a variant as under selection if any of its LD proxies, or itself, reached Fst ≥ 0.2 or POSTERIOR ≥ 0.99. Since the selection signal is confounded by the number of LD proxies, where the more LD proxies a variant had, the more likely it could be defined as under selection, we thus stratified the enrichment testing by counts of LD proxies into seven bins: 0, 1-4, 5-9, 10-19, 20-49, 50-99, ≥100. We combined the stratified 2x2 tables with the Cochran–Mantel–Haenszel test, reporting the common odds ratio and its 95% confidence interval. Signals and nulls are thus only ever contrasted within a shared LD-tag bin. Strata lacking either group or either outcome are dropped. We then calculated the adjusted P-value with the Benjamini–Hochberg procedure across the 15 traits.

### Genetic clustering using bNMF

To identify genetic clusters based on genome-wide significant variants associated with hematological traits, we used a previously described soft clustering bNMF pipeline^47,48^.

Briefly, we took all 8,168 sentinel variants (**Table S3**), excluded variants with MAF<1% or variants in the HLA region, and then LD-pruned the remaining variants (*r*^2^<0.05) with LDlink using LD patterns in three populations from the 1000 Genomes Project (CEU, YRI, JPT)^106^. This resulted in a list of 1,653 variants. For each variant, we retrieved the meta-analysis results for the 15 hematological traits and harmonized the direction of effects (“beta”) to be consistent for the same allele across traits. We z-score-transformed the results by dividing effect sizes by standard errors. We calculated Pearson’s correlation coefficient for each pair of traits: we removed three traits (HCT, MCH and WBC) because of their strong correlation (Pearson’s *r*>0.8) with other traits (HGB, MCV and NEU, respectively). We ran bNMF on this data matrix using publicly available scripts with 1,000 runs and 10,000 iterations (https://github.com/gwas-partitioning/bnmf-clustering). Using more iterations did not impact the results. To annotate the genetic clusters, we identified genes closest to variants in each cluster as well as genes linked by enhancer-to-gene predictions^63^. For each cluster, we performed pathway analyses in Enrichr^107^ using genes that map to variants with bNMF weight in the top 10%. We arbitrarily assigned a label to each cluster (ERY_mature, ERY_precursor, Platelet1, Platelet2, Inflammation) by considering enrichment terms for biological pathways, ontologies and cell-types. We distinguished the two RBC clusters because ERY_precursor, but not ERY_mature, was strongly associated with reticulocyte counts in the UKBB.

### Polygenic scores (PS) and pheWAS in UKBB

We calculated pPS using the bNMF weights and the number of effect alleles for each of the 1,653 variants included in the clustering. For the blood-cell trait-specific traditional PS, we used the effect size and effect alleles for sentinel variants, excluding HLA variants and variants with a MAF<1% (to be comparable with the pPS). We performed the pheWAS in 409,216 European-ancestry participants using the imputed genotype data from the UKBB. Associations between each (p)PS and 795 ICD-10 diagnosis-derived phenotypes (phecodes) were tested using logistic regression. Traits with fewer than 500 cases were excluded to ensure sufficient statistical power, as recommended^108^. All analyses were adjusted for age, sex, and the first 10 principal components (PCs) of genetic ancestry, and were conducted using the PheWAS R package^109^. Statistical significance was defined using a Bonferroni-corrected threshold (P-value<0.05/795 traits tested = 6.29x10^-5^) or a false discovery rate <5% (Benjamini-Hochberg method).

### pheWAS analyses in All of US

PheWAS analyses were processed by ancestry (as defined by the AoU ancestry predictions). Polygenic scores were computed using the PLINK2 --score function on the “WGS short read snp-indel acaf-threshold” genotypes. From the AoU person datatable, birth_datetime and sex_at_birth_concept_id were extracted. Age was computed by subtracting birth_datetime from the date the analysis was run. From the AoU condition_occurrence and concept datatables, ICD codes were extracted. ICD codes were then converted to Phecodes using the Phecode map (“https://phewascatalog.org/phewas/_w_3494271dba2742b1a77cfc7926d714b9/data/Phecode_map_v1_2_icd9_icd10cm.csv.zip”). Association with each Phecode was tested using the Python statsmodels.api package, with age and sex as covariates. Only individuals having one of the 2 most frequent sexes (sex_at_birth_concept_id) and only Phecodes with at least 20 cases were tested. Bonferroni correction was applied to account for multiple testing. The cross-ancestry PheWAS analysis was processed as above, including all ancestries together, but with individuals from the discovery phase removed. The first 16 principal components were also used as covariates. We identified independent AoU participants by subtracting from the WGS version 9 dataset individuals used in the BCX3 discovery effort (version 7).

### Aggregate testing of rare variants in the UKBB

We annotated all genetic variants using Ensembl VEP (v.115), alongside a range of specialised tools and resources: LOFTEE^110^, SpliceAI^111^, AlphaMissense^112^, CADD^113^, UTRannotator^114^, PromoterAI^115^, GERP^116^, and JARVIS^117^; a docker for annotating variants is provided (https://github.com/ExeterGenetics/exeter_wgs_vep_v2026). To identify conditionally independent protein-coding and non-coding proximal (regulatory) regions of the genome associated with each phenotype tested, that were insufficiently powered for single-variant analysis but harbor allelic series of causal variants, we subsequently performed rare variant (MAF<0.1%) genomic aggregate association testing, using regenie, as described^80^. Each variant mask consisted of several variants with different consequences: protein-coding exons, *cis* enhancers/promoters, proximal regulatory (±5kb around the UTRs), UTR regions, and one of the above scores and/or predicted coding consequences. For example, for a variant to be classified as missense CADD > 25, it must change a codon of an exon of a gene transcript and be predicted to be highly deleterious.

Regenie performs four types of genome aggregate tests: (1) standard BURDEN tests, under the assumption that each variant in a given gene unit mask has approximately the same effect size and sign on the phenotype; (2) SKAT tests, where the sign of association of each variant in the unit is allowed to vary; (3) ACAT tests, where the sign of association of each variant in the unit can differ and only a small number of variants in the mask need be associated; and (4) ACAT-O, which is an omnibus test of BURDEN, SKAT and ACAT that aims to maximize the statistical power across the three tests.

To determine which rare variant aggregate signals were caused or confounded by residual LD and haplotype structure with other aggregates, particularly for non-coding regulatory regions proximal to causal protein-coding regions, if at least one aggregate passed our significance threshold on a chromosome we performed a forward stepwise regression. Starting from the most strongly associated aggregate (by P-value), per phenotype and per chromosome, we performed an additional aggregate testing analysis for aggregates reaching genome-wide significance for that phenotype and chromosome, adjusting for all variants in the top signal (using regenie’s –condition-list flag). This process is repeated, with more variants added from the next most strongly associated aggregate, until no aggregate remains genome-wide significant. Because of LD complexity at the α-globin cluster on chromosome 16, we were not able to test these genes in our pipeline. Moreover, upon inspection of the burden results, we noted an over-representation of the repetitive and somatically rearranged genes located within the immunoglobulin clusters on chromosomes 2, 14 and 22. We removed these genes from our final set of aggregate results.

### Replication of aggregate rare variant testing in TMM

We tested the coding aggregate-trait associations of the UKBB for replication using the East Asian population of TMM. We performed rare variant aggregate association testing (MAF<0.1%) using STAARpipeline^86,118^, a regression-based framework that adjusts for covariates, population structure and relatedness by fitting linear mixed models. Models were adjusted for sex, age, age-squared, the top 10 principal components and subcohort in TMM. Variants were annotated using the FAVOR annotator, and rare coding variants were aggregated per gene (GENCODE) into five masks: (1) putative loss-of-function (pLoF), (2) pLoF or disruptive missense (pLoF-Ds), (3) missense, (4) disruptive missense and (5) synonymous variants. We used the STAAR-O test as the primary replication test.

Since masks in the UKBB were defined with a different annotation framework, we mapped each UKBB coding mask to the closest STAAR coding masks. High- and low-confidence LoF masks, including those defined by the 50-bp NMD rule (hc_lof, lc_lof, lof_50bp_pass and lof_50bp_fail), were mapped to pLoF. The combined damaging and LoF mask (combined_damaging_lof) were mapped to pLoF-Ds. Missense variants with high AlphaMissense and CADD scores (missense_high_am_cadd) were mapped to disruptive missense. Missense and synonymous variants were mapped directly to the same annotations. The intronic SpliceAI masks had no STAAR counterpart. Genes were matched by symbol after harmonising gene symbols between the two annotations.

### Gene expression analysis in single-cell multiome dataset of human hematopoiesis

We integrated a single-cell multiomic map of human hematopoiesis comprising paired chromatin accessibility and RNA expression profiles to assess the cell-type-specific expression of genes identified through rare-variant aggregate analysis^49^. Due to differences in gene annotations, a subset of the genes (26 of the 243) were excluded from this analysis (**Table S14**). Genes were considered expressed in a given cell-type if RNA reads were detected in more than 10% of cells within that cell-type. To assess whether rare-variant aggregate genes were preferentially expressed in their corresponding cell-types, we performed a permutation test in which the same number of genes was randomly sampled from the pool of all genes expressed during hematopoietic development. This procedure was repeated 10,000 times, and the observed number of genes expressed in their corresponding cell-types was compared with the empirical distribution generated from the randomly sampled gene sets.

### Connecting non-coding variants and causal genes

For each of the sentinel variants (**Table S3**), we retrieved variants in strong LD (*r*^2^>0.8) in any of the populations available in TOP-LD^64^. To identify cell-type-specific variant-to-gene links, we used predictions from the scE2G model (E2G.Score.qnorm score >0.164) and the following cell-type-hematological trait combinations: erythroid (all RBC traits, platelet, MPV), myeloid (platelet, MPV, all WBC traits), lympB and lympC (WBC and LYM counts)^63^. As prioritized causal genes, we used significant genes based on our aggregate association analyses of the UKBB (considering coding and non-coding aggregates) (**Table S16**). We identified variant-enhancer-gene trios when a variant (sentinel or LD proxy) was located in an enhancer connected to a gene significant in the aggregates analyses for the same phenotype. We obtained chromatin accessibility (ATAC-sequencing) from hematopoietic cells from ref. ^119^. We visualized loci using the online version of IGV (https://igv.org/app/).

To test functional relevance of the variant-enhancer-gene trios, we computed the concordance between RNA and chromatin accessibility by leveraging the single-cell multiomic map of human hematopoiesis. Cells within the hematopoietic cell development were subclustered using means k-clustering (k=120) on the UMAP embeddings. Quantile normalized count matrices for the RNA and ATAC modalities were generated individually in pseudobulk. Following log_2_-transformation, Pearson correlation coefficients (PCCs) between chromatin accessibility and gene expression were calculated for all CRE–gene pairs within 250 kb. Statistical significance was assessed using R’s cor.test() function, with P-values calculated against a Student’s t-distribution under the null hypothesis of zero population correlation.

### Generative AI

We used generative AI to annotate the functions of the genes identified by aggregate testing (**Table S18**) and to optimize the code to draw the figures. We reviewed all output from the AI models.

## Data availability

[PENDING] The BCX3 (unconditional and conditional) meta-analyses are available from the GWAS Catalog.

## Code availability

Codes to analyze the data and draw the figures presented in this article are available from GitHub (https://github.com/lettre-lab/BCX3) and Zenodo (https://doi.org/10.5281/zenodo.24794609)^120^.

## Acknowledgments

We thank all study participants who contributed to this project. We acknowledge the support of the Digital Research Alliance of Canada (https://www.alliancecan.ca/en). We gratefully acknowledge All of Us participants for their contributions, without whom this research would have been much more limited. We also thank the National Institutes of Health’s All of Us Research Program for making available the participant data examined in this study. The research utilized data from the UK Biobank resource, carried out under UK Biobank application number 103356. UK Biobank protocols were approved by the National Research Ethics Service Committee. This study was supported by the National Institute for Health and Care Research Exeter Biomedical Research Centre. The views expressed are those of the authors and not necessarily those of the NIHR or the Department of Health and Social Care. This research was supported in part by the Intramural Research Program of the National Institutes of Health (NIH) of the United States. The contributions of the NIH author(s) were made as part of their official duties as NIH federal employees, are in compliance with agency policy requirements, and are considered Works of the United States Government. However, the findings and conclusions presented in this paper are those of the author(s) and do not necessarily reflect the views of the NIH or the U.S. Department of Health and Human Services. This work utilized the computational resources of the NIH HPC Biowulf cluster (https://hpc.nih.gov). We are sincerely grateful to all participants and the staff members of the Tohoku Medical Megabank Organization. A full list of members is available at https://www.megabank.tohoku.ac.jp/english/a220901/. We also thank the Consortium for the integrated analysis of genomic, medical, and health information for supporting the WGS data of Tohoku Medical Megabank. Acknowledgments for the studies involved in the TOPMed Project are available in the **Supplementary Note**.

## Author contributions

Conceived the project: ADJ, APR, GL, LMR, MKM, PLA and QS. Acquired funding: ACM, ADJ, APR, GL, JIR, LMR, LRY, MHC, MW, PLA, PSdV, RAM, SSR, VGS, YL and YO. Administered the project: ADJ, APR, GL, LMR and PLA. Provided oversight and leadership: ADJ, APR, GL, LMR, PLA, QS and YL. Performed genome-wide association studies: BT, GH, QS, TO and GTh. Performed burden analyses: GH and TO. Curated and quality-controlled data: AC, ACM, ADJ, AM, AN, BDM, BT, DFG, EEK, FT, GH, GL, GTa, GTh, IJ, JB, JIR, JPL, JW, KSL, LMR, LRY, MF, M-HC, MH, MHC, MKM, MMW, MY, NLS, PLA, PS, PSdV, QS, SNT, SSR, TEH, TO, UT, YI and YO. Performed meta-analyses: M-HC. Provided AoU and MVP replication results: APR, AMS, BT, LMR and NS-A. Performed analyses of natural selection: QS. Analyzed somatic variants: APR, GL and KSL. Analyzed genetic clusters and performed pheWAS in UKBB and AoU: AC, GL and KSL. Predicted variant-to-gene links: GL and KSL. Provided and analyzed the single-cell multiome data: AJL and VGS. Developed the methodology: AC, FT, GH, GL, JW, KSL, M-HC, PLA and QS. Wrote the manuscript, produced figures and tables, and revised the manuscript: AC, AJL, APR, BT, FT, GH, GTh, GL, KSL, M-HC and TO with contributions from all authors.

