## Supplementary Figures for "Analyzing 712,330 genomes across populations connects blood-cell trait variants to hematopoietic lineages, natural selection, effector genes, and human diseases"

**TABLE OF CONTENTS**

| **Phenotype definitions and quality-control filtering in All of Us (AoU)** | **3** |
| --- | --- |
| **Figure S1.** Lineage-specific regulation of *SLC8A3* at the rs61978213 MPV locus. | **7** |
| **Figure S2.** Correlation between Fst and ancient DNA posterior probability of selection. | **9** |
| **Figure S3.** Radar plots of effect sizes (beta) for ten somatic variants identified in the WGS BCX3 dataset. | **10** |
| **Figure S4.** Allelic imbalance based on sequencing reads for 10 somatic variants identified in the BCX3 WGS-based meta-analyses of hematological traits. | **11** |
| **Figure S5.** Forest plots of phenome-wide association study (pheWAS) results in All of Us (AoU). | **12** |
| **Figure S6.** Replication of UKBB rare coding-variant aggregates in TMM. | **15** |
| **Figure S7.** Assessment of *cis*-regulatory links between variant-harboring accessible elements and their target genes inferred by scE2G. | **16** |
| **Supplementary references** | **17** |
| **Supplementary Acknowledgments & Funding** | **18** |

**1. Phenotype definitions and quality-control filtering in All of Us (AoU)**

We used the following inclusion and exclusion criteria for the types of measurements to include and converted the units to be of one type per phenotype.

Measurement Types included in analyses

a. Concept_ids: 37045722, 37043992, 37042222, 37060474, 37040193, 37060904, 37037425, 37059055, 37065843, 37071701, 37041261, 37045413, 37068065, 37070108, 37072252.

b. Types included: Automated Counts & General measurements (ex. Erythrocytes [#/volume] in Blood, MCV [Entitic volume], etc.

c. Excluded measurement terms: "Moles", "Presence", "Oximetry", "calculation", "Impedance", "Centrifugation", "nucleated", "Estimate", "Morphology", "microscopy", “Manual”, “Rees-Ecker”.

d. For RBC distribution width, [ratio] was used and not [Entitic volume].

e. Units:

| **Phenotypes** | **unit_source_ value** | **unit_concept_name** | **Conversions** |
| --- | --- | --- | --- |
| Red blood cell count | "10*3/mm3", "10*6/mm3", "m/uL", "10*6/uL", "/uL", "10*12/L", "282113003","m/mm3" | "Meter per microliter", "Meter per cubic millimeter", "million per microliter", "thousand per cubic millimeter" | “/uL” *1000 |
| Hemoglobin | "g/dL", "258795003", "g/dL calc" | "gram per deciliter", "gram per liter" | "gram per liter" /10 |
| Mean corpuscular volume and mean platelet volume | "fL", "258775009” | "femtoliter" |  |
| Mean corpuscular hemoglobin | "pg", "pg/ cell ", "258687006" | "picogram", "picogram per cell" | "/uL"*1000 |
| Mean corpuscular hemoglobin concentration | "g/dL", "258795003", "g/dL calc " | "gram per deciliter", "gram per deciliter calculated" | "/uL"*1000 |
| Red blood cell distribution width and hematocrit | "%", "415067009", "118582008" | "percent", "Percent" |  |
| White blood cell count | "10*3/uL", "10*9/L", "10*9/mL", "10*3/mm3", "K/mm3", "K/uL", "282113003", "10*3/mL", "/mm3", " cells /uL" | "cells per microliter", "Kelvin per microliter", "thousand per microliter", "Kelvin per cubic millimeter", "thousand per cubic millimeter", "billion per liter", "thousand per milliliter", "nL", "per cubic millimeter", "cells per microliter" | "10*9/mL", "/mm3", "cells/uL")  per cubic millimeter", "cells per microliter"  / 1000, |
| Basophil, Eosinophil, Lymphocyte, Monocyte, Neutrophil, | "10*3/uL", "10*9/L", "10*9/mL", "10*3/mm3", "K/mm3", "K/uL", "282113003", "10*3/mL", "/mm3", "cells/uL", “%” | "cells per microliter", "Kelvin per microliter", "thousand per microliter", "Kelvin per cubic millimeter", "thousand per cubic millimeter", "billion per liter", "thousand per milliliter", "nL", "per cubic millimeter", "cells per microliter", “percent” | "10*9/mL", "/mm3", "cells/uL")  per cubic millimeter", "cells per microliter"  / 1000,  *% and percent matched to WBC same day measurements |
| Platelet count | "10*3/uL", "10*9/L", "10*9/mL", "10*3/mm3", "K/mm3", "K/uL", "282113003", "10*3/mL", "/mm3", "cells/uL", "/uL" | "cells per microliter", "Kelvin per microliter", "thousand per microliter", "Kelvin per cubic millimeter", "thousand per cubic millimeter", "billion per liter", "thousand per milliliter", "nL", "per cubic millimeter", "cells per microliter", "thousand per microliter" | “/uL” *1000 |

Phenotype exclusion

We excluded samples with certain diagnoses or procedure history and samples with apparent unit coding errors.

| **Group name** | **SNOMED Code** | **N individuals** |
| --- | --- | --- |
| Lymphoproliferative disorder | 277466009 | 5658 |
| Myeloproliferative disorder | 425333006 | 2062 |
| Chemotherapy | 367336001 | 989 |
| Lymphatic, spleen and bone marrow procedures | 234244004 | 1466 |
| Congenital anemia | 63565007 | 1682 |
| Hemoglobinopathy | 80141007 | 3500 |
| Human immunodeficiency virus infection | 86406008 | 5193 |
| End-stage renal disease | 46177005 | 4391 |
| Dialysis procedure | 108241001 | 432 |
| Splenectomy | 234319005 | 100 |
| Cirrhosis of liver | 19943007 | 5703 |
| Congenital neutropenia | 434895 | 44 |
| Aplastic Anemia | 137829 | 546 |

We observed clear multimodal distributions corresponding to measurements having been registered with the wrong unit. Typically 1000 times the correct value. We therefore excluded extreme values with the following limits, after unit conversion based on recorded units.

| **Phenotypes** | **Exclusion** |
| --- | --- |
| Red blood cell count | > 100 \| <0.01 |
| Hemoglobin | > 25 \| <1 |
| Hematocrit | > 60 \| <5 |
| Mean corpuscular volume | > 150 \| <20 |
| Mean corpuscular hemoglobin | > 100 \| <5 |
| Mean corpuscular hemoglobin concentration | > 100 \| <5 |
| Red blood cell distribution width | > 100 \| <1 |
| White blood cell count | > 100 \| <0.01 |
| Relative basophil count | >10 |
| Relative eosinophil count | >10 |
| Relative lymphocyte count | > 100 \| <0.01 |
| Relative monocyte count | > 20 \| <0.001 |
| Relative neutrophil count | > 100 \| <0.01 |
| Platelet count | >2000 \| <1 |
| Mean platelet volume | > 100 \| <0.01 |

And we removed any measurements >6 standard deviations away from the mean of the median:

| Phenotype | Mean (sd) | Median | q1 | q2 | N measurements | N people |
| --- | --- | --- | --- | --- | --- | --- |
| Red blood cell count | 4.27(0.99) | 4.45 | 3.9 | 4.7 | 1363411 | 97684 |
| Hemoglobin | 12.52(2.08) | 13.16 | 11.3 | 14 | 1763546 | 124491 |
| Hematocrit | 37.61(5.89) | 39.46 | 34.2 | 41.7 | 1916410 | 128632 |
| Mean corpuscular volume | 89.18(6.24) | 89.19 | 85.9 | 93 | 1702778 | 125687 |
| Mean corpuscular hemoglobin | 29.61(2.54) | 29.76 | 28.3 | 31.2 | 1689932 | 123559 |
| Mean corpuscular hemoglobin concentration | 33.19(1.33) | 33.32 | 32.4 | 34.1 | 1746478 | 128912 |
| Red blood cell distribution width | 14.26(2.04) | 13.68 | 13 | 14.9 | 1683475 | 124676 |
| White blood cell count | 7.88(3.65) | 7.3 | 5.6 | 9.29 | 1386522 | 97600 |
| Relative basophil count | 0.04(0.12) | 0.033 | 0 | 0.6 | 769289 | 74626 |
| Relative eosinophil count | 0.17(0.2) | 0.15 | 0.09 | 0.2 | 801590 | 76115 |
| Relative lymphocyte count | 1.82(1.51) | 1.87 | 1.2 | 2.2 | 798531 | 76457 |
| Relative monocyte count | 0.59(0.37) | 0.56 | 0.4 | 0.7 | 792277 | 76351 |
| Relative neutrophil count | 5.15(3.31) | 4.67 | 3.15 | 6.18 | 843934 | 82001 |
| Platelet count | 250.91(89.59) | 247.8 | 195 | 292 | 1427310 | 97954 |
| Mean platelet volume | 9.37(1.45) | 9.45 | 8.2 | 10.4 | 1141373 | 93820 |

### **Figure S1.** Lineage-specific regulation of *SLC8A3* at the rs61978213 MPV locus. (**a**) Single-cell chromatin accessibility analysis of human bone-marrow cells from GSE194122. Cells were ordered along the dataset-provided ATAC pseudotime trajectory from hematopoietic stem cell/megakaryocyte–erythroid progenitor (HSC/MK-E) states toward erythroid maturation and divided into pseudotime deciles. The percentage of cells with accessible chromatin at the rs61978213-containing ATAC peak (GRCh38 chr14:70,186,797–70,187,274; solid line, left axis) and mean ATAC-derived *SLC8A3* gene activity (dashed line, right axis) both progressively decline along the trajectory, indicating closure of the rs61978213 regulatory element and loss of *SLC8A3* regulatory activity during erythroid differentiation. (**b**) *SLC8A3* expression in Day-7 control cells from the independent GSE305979 single-cell RNA-seq megakaryocyte-differentiation dataset. Bars show pooled mean normalized *SLC8A3* expression and symbols show values from the two experimental replicates for erythroid cells, megakaryocyte/erythroid/mast progenitors (MEMP), megakaryocyte progenitors, and megakaryocytes. *SLC8A3* expression is preferentially retained in the megakaryocytic branch, with approximately threefold higher pooled expression in megakaryocyte progenitors and megakaryocytes than in contemporaneous erythroid cells. (**c**) Integrated model of lineage-specific regulation at the rs61978213 locus. The rs61978213-containing element is accessible in early HSC/MK-E states and overlaps a GATA1- and FLI1-occupied region identified by ChIP-seq in primary human megakaryocytes^1^. During erythroid differentiation, the element closes and *SLC8A3* regulatory activity decreases, whereas *SLC8A3* RNA is preferentially retained during megakaryocytic differentiation. Sequence analysis predicts that the MPV-increasing rs61978213-A allele weakens an SNP-centered ETS/FLI1 motif within this element^2^. These observations support a model in which rs61978213-A reduces *SLC8A3*/NCX3 expression in the megakaryocyte–platelet lineage, potentially altering Ca^2+^ handling and platelet size. Panels A and B represent observed single-cell data; the enhancer-to-*SLC8A3* relationship and downstream NCX3/Ca^2^⁺/MPV pathway depicted in panel C are mechanistic interpretations requiring functional validation.

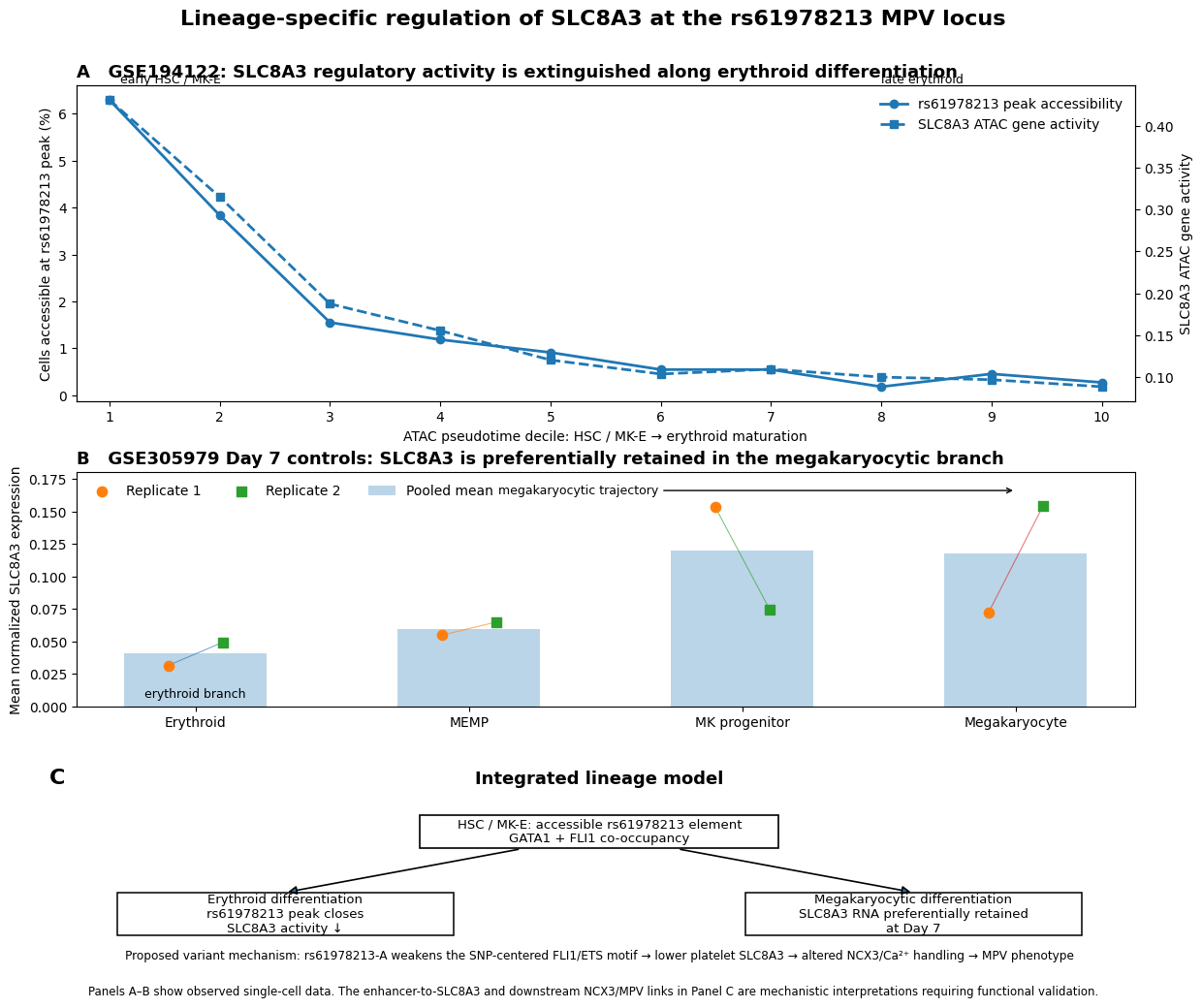

**Figure S2.** Correlation between Fst and ancient DNA posterior probability of selection. Each dot represents a unique BCX3 lead variant. The x-axis shows the maximum Fst among all the pairwise Fst statistics across the nine included populations. The y-axis shows the posterior probability of selection from Akbari et al.^3^. Pearson correlation between the two axes is *r*=0.104, with P-value = 8.1x10^-17^.

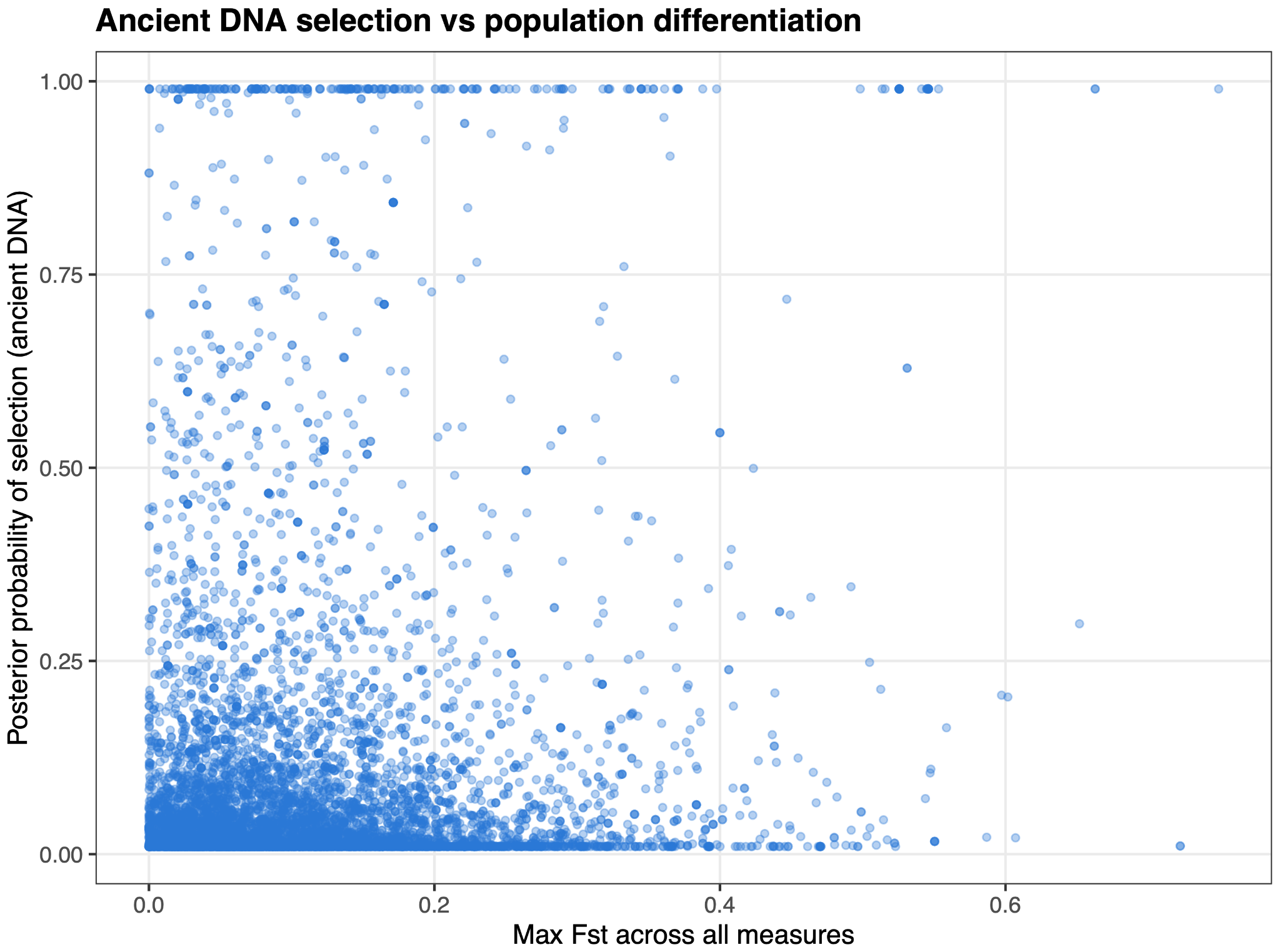

**Figure S3.** Radar plots of effect sizes (beta) for ten somatic variants identified in the WGS BCX3 dataset. (**a**) Red blood cell traits. (**b**) White blood cell traits. (**c**) Platelet traits.

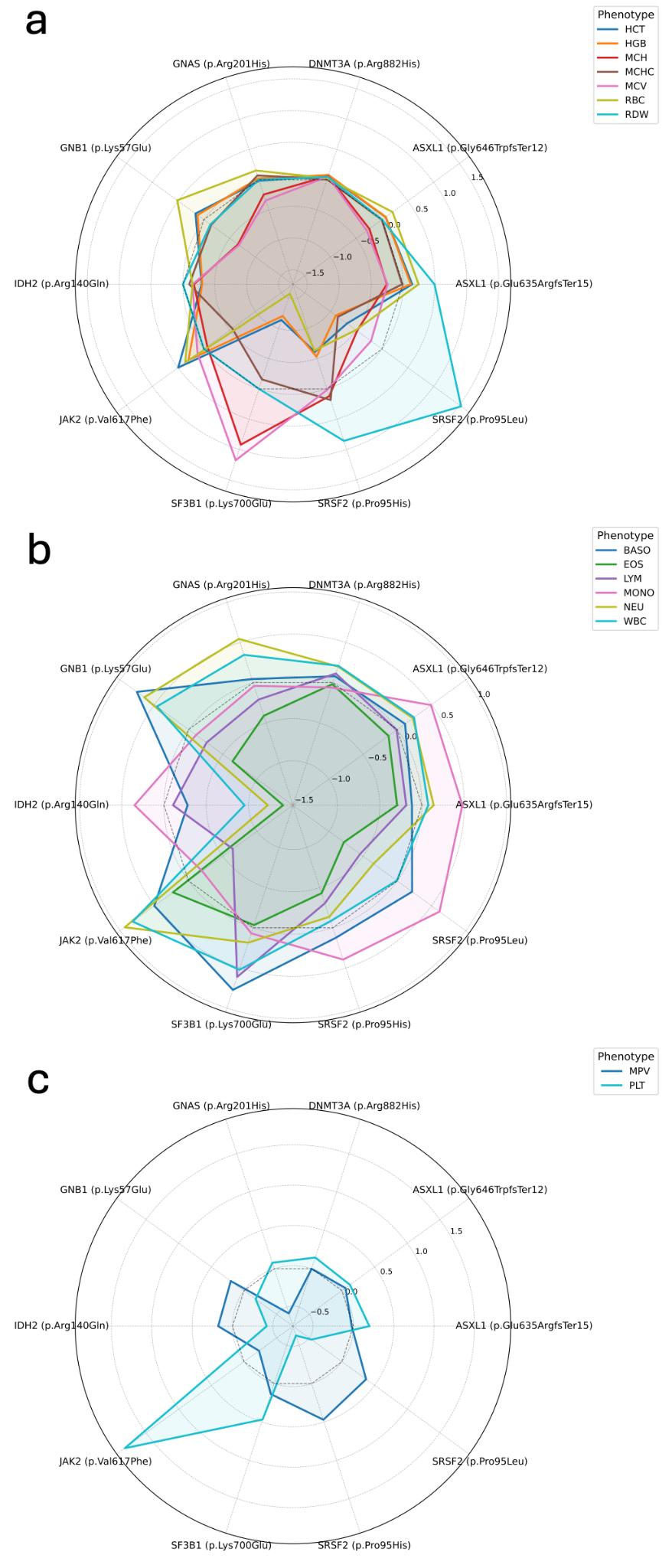

**Figure S4.** Allelic imbalance based on sequencing reads for 10 somatic variants identified in the BCX3 WGS-based meta-analyses of hematological traits. In contrast, a novel missense variant in *UBA1* (rs2070169) shows the expected allelic REF:ALT ratio. Data was extracted from the TOPMed Bravo and gnomAD browsers. (**a**) REF:ALT ratio in heterozygous carriers. The expected ratio for a germline variant is 0.5. (**b**) Expected allele balance towards reference allele on heterozygous sites (ABE) vs. average z-scores of allele balance towards reference allele on heterozygous sites (ABZ).

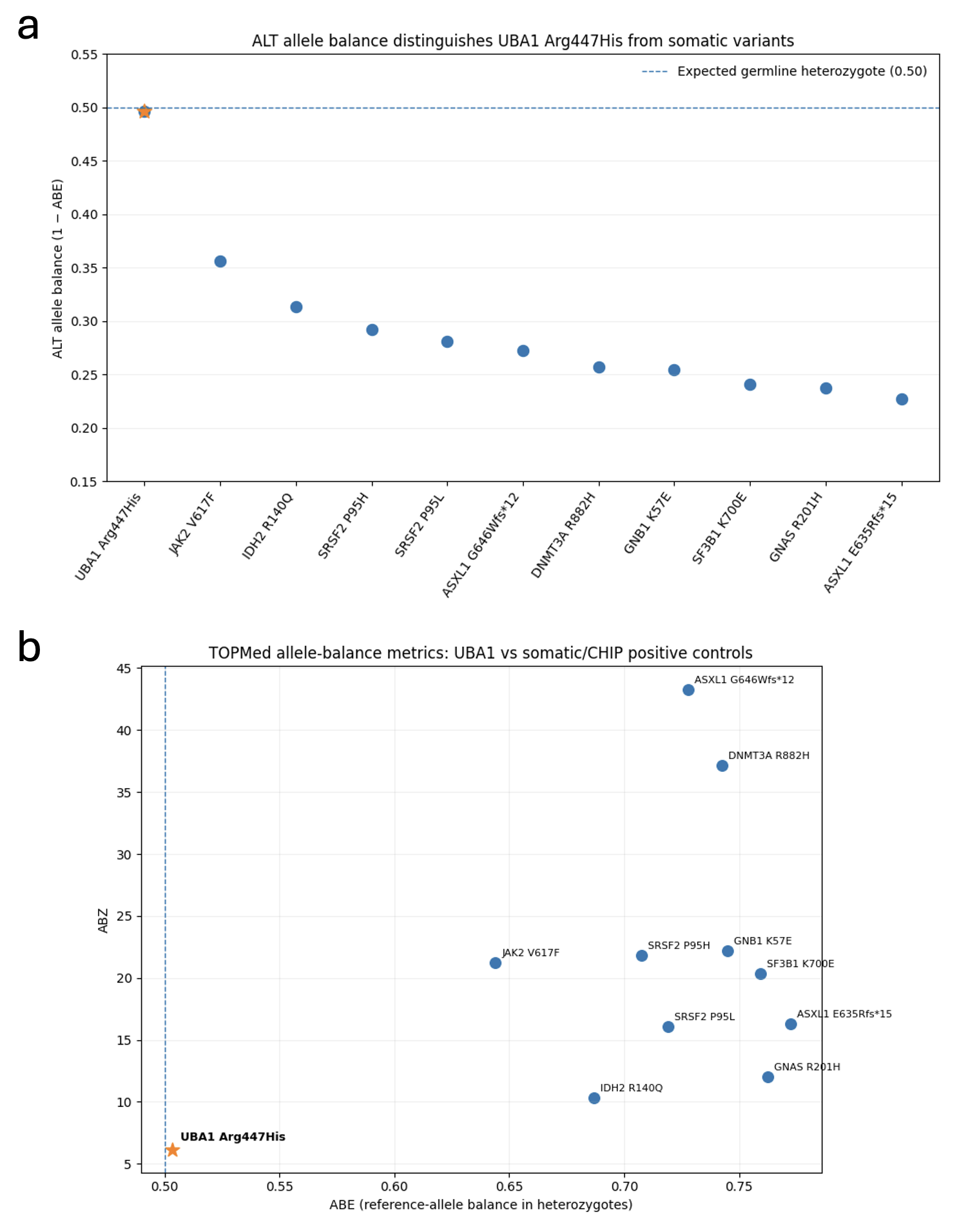

**Figure S5.** Forest plots of phenome-wide association study (pheWAS) results in All of Us (AoU). We only included diseases that replicated in AoU European-ancestry participants (same direction of effect as in the UK Biobank (UKBB), nominal P-value <0.05). See **Table S13** for all results. We did not estimate effect sizes when the number of cases was low.

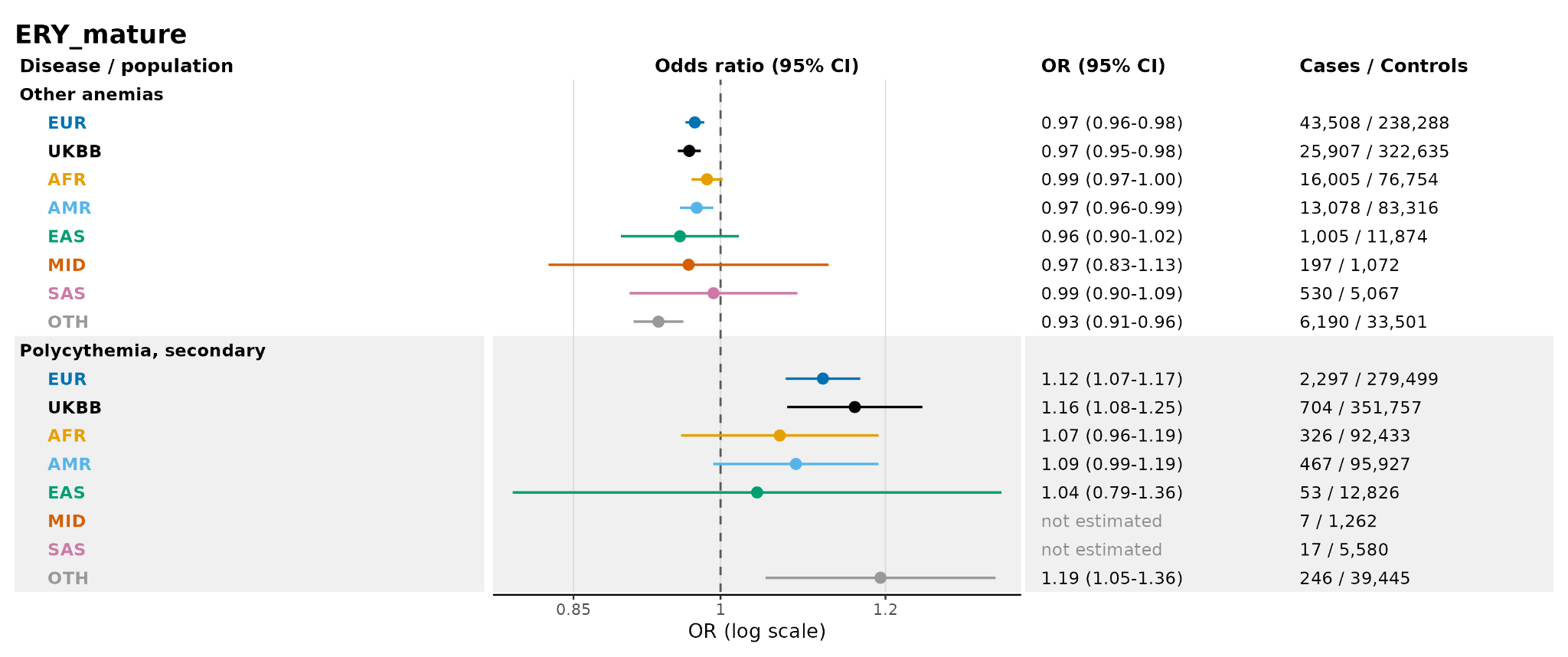

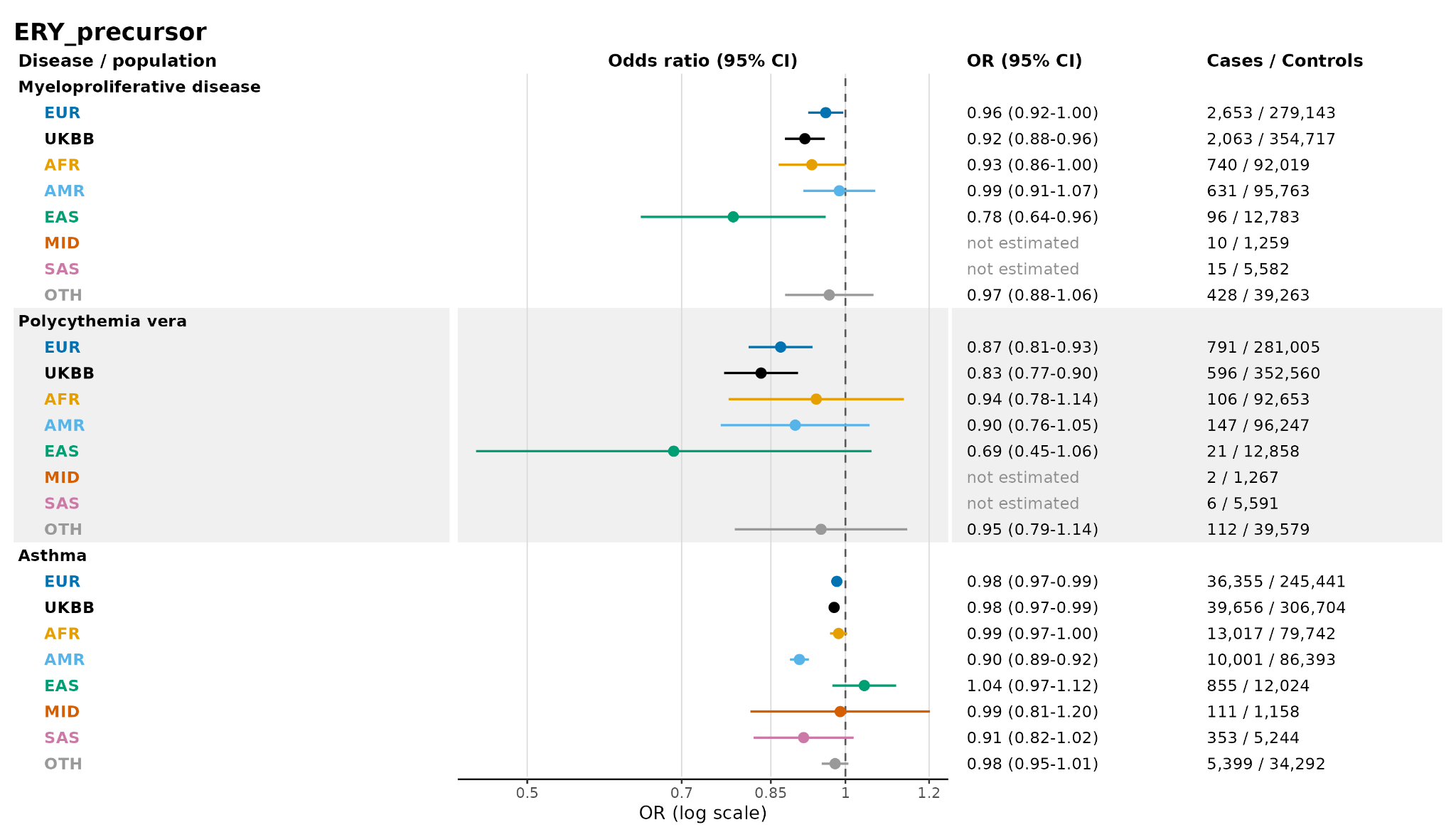

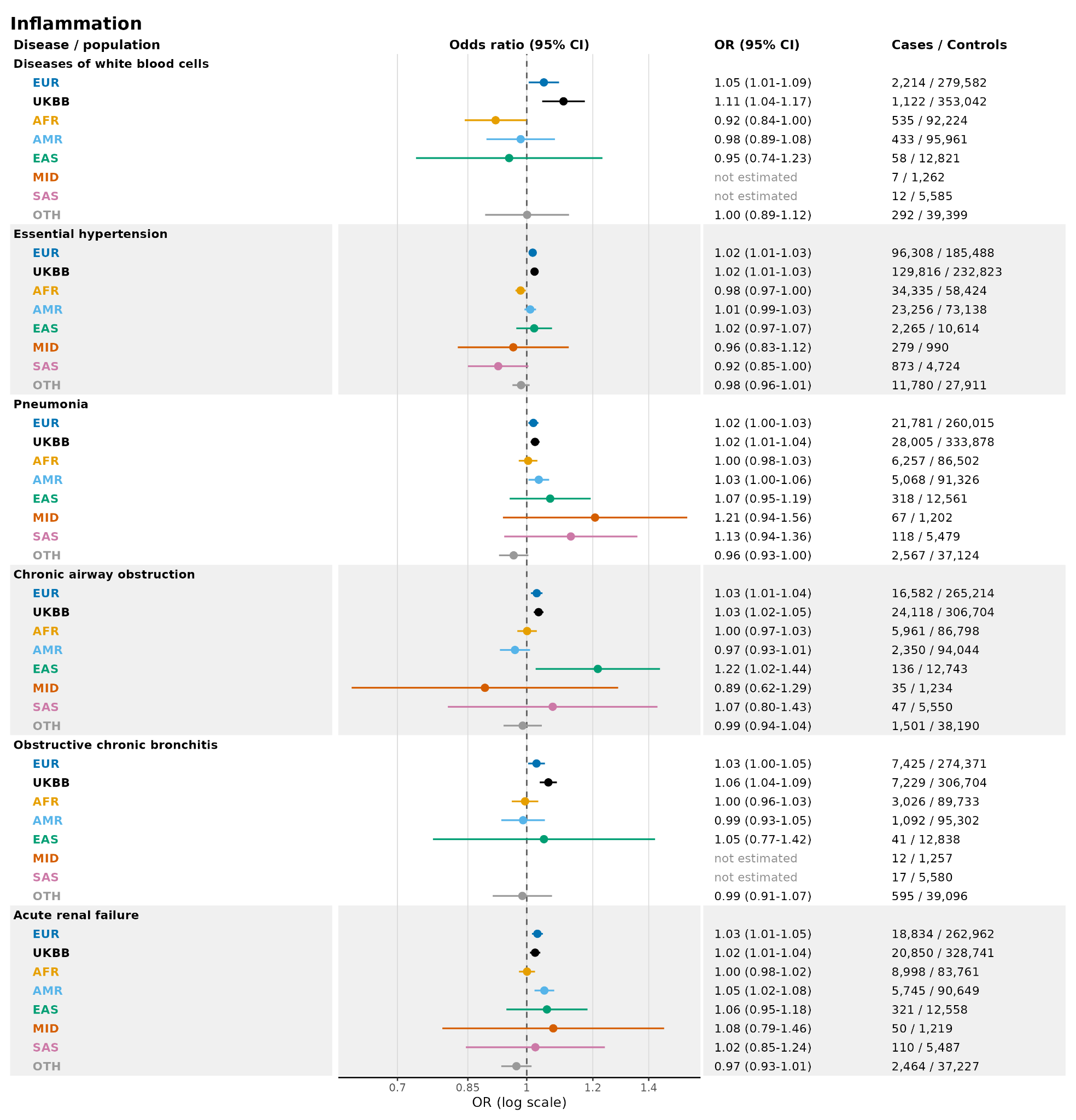

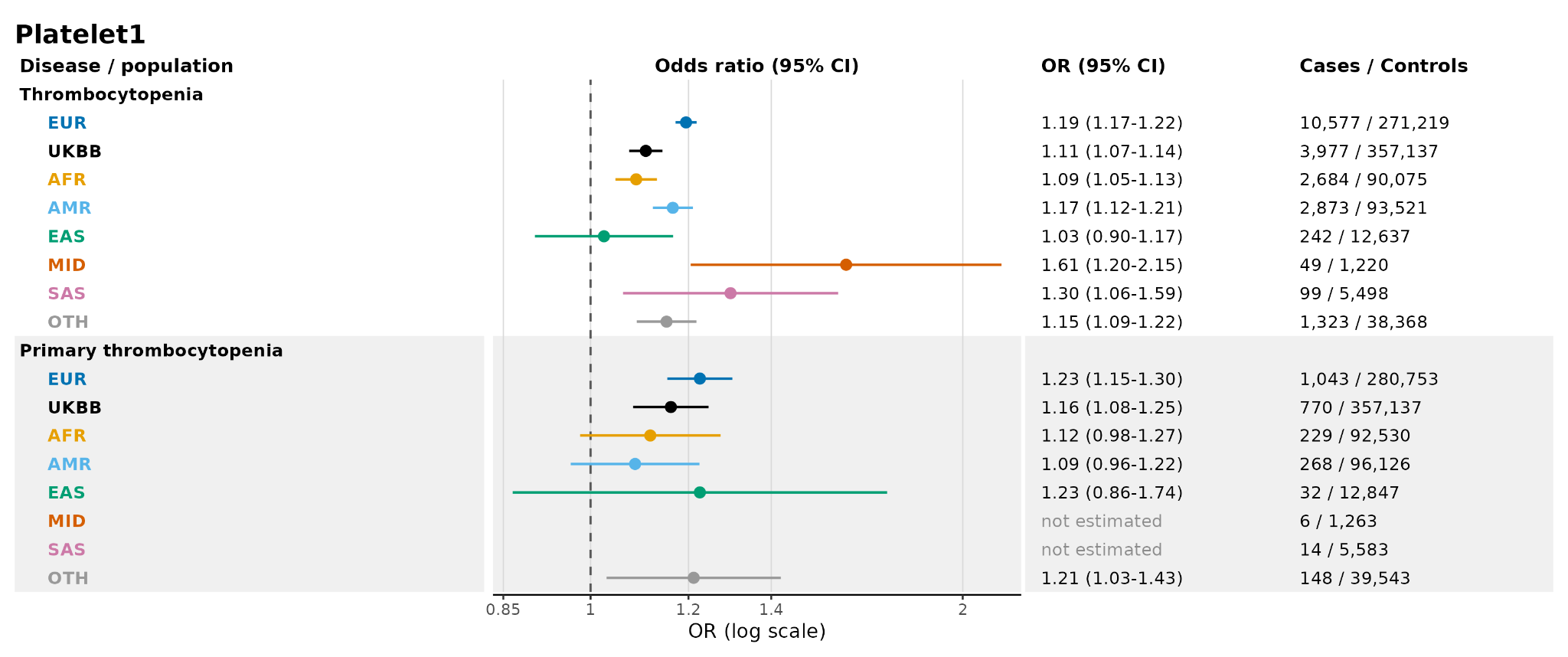

**Figure S6.** Replication of UKBB rare coding-variant aggregates in TMM. Each point represents one of the 277 UK Biobank coding aggregates that could be tested in TMM (**Table S16**). The x-axis shows the UK Biobank P-value, and the y-axis shows the TMM P-value from the STAAR-O test using rare variants (MAF<0.1%) in the corresponding variant annotation mask.

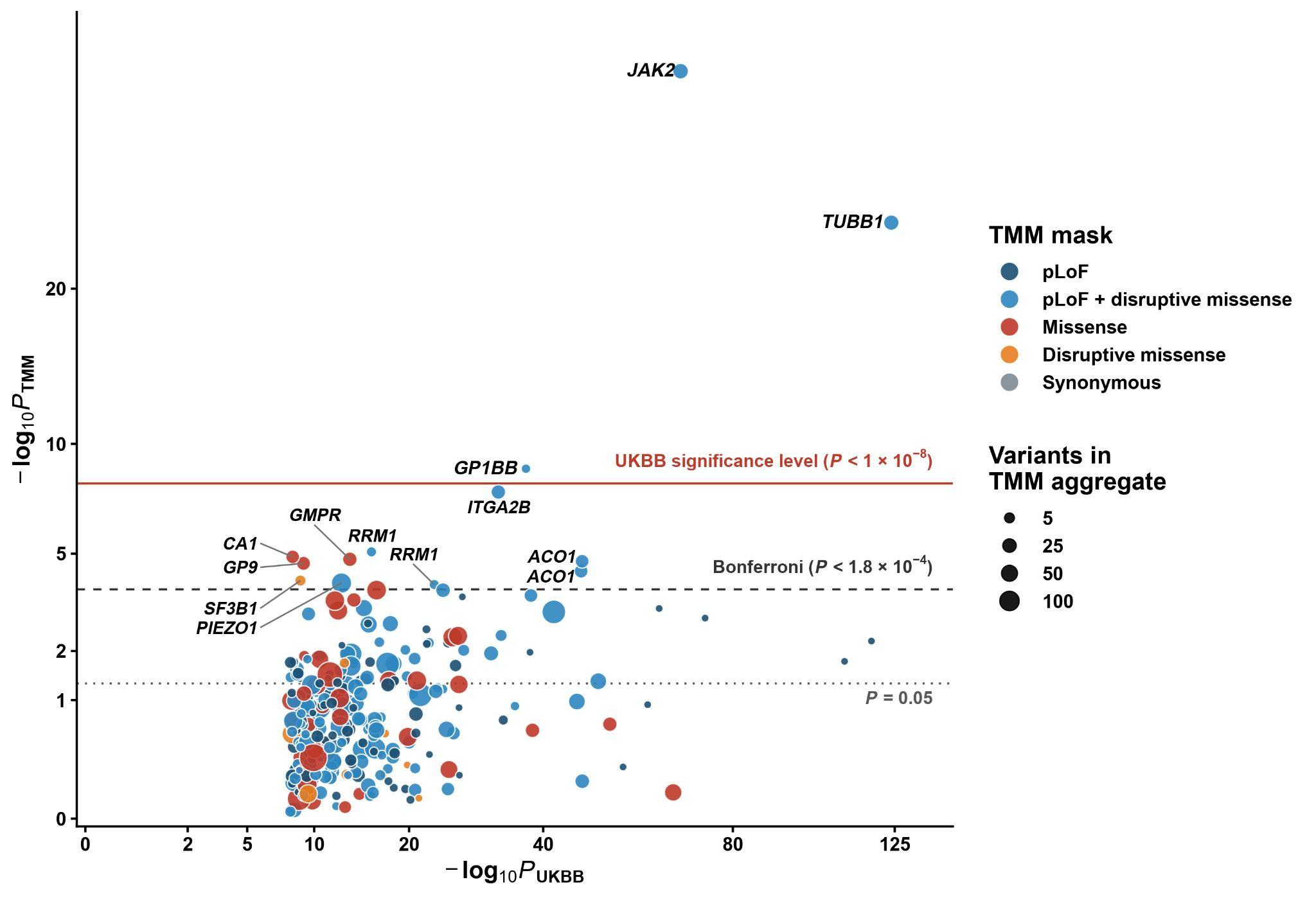

**Figure S7.** Assessment of *cis*-regulatory links between variant-harboring accessible elements and their target genes inferred by scE2G. Ridge plots show the Pearson Correlation Coefficients (PCCs) between paired RNA expression and ATAC accessibility profiles, computed across 120 K-means subclusters of single cells spanning hematopoietic development. The concordance between accessibility of variant-harboring elements and target gene expression was compared with that of all element-gene pairs within a 250kb window.

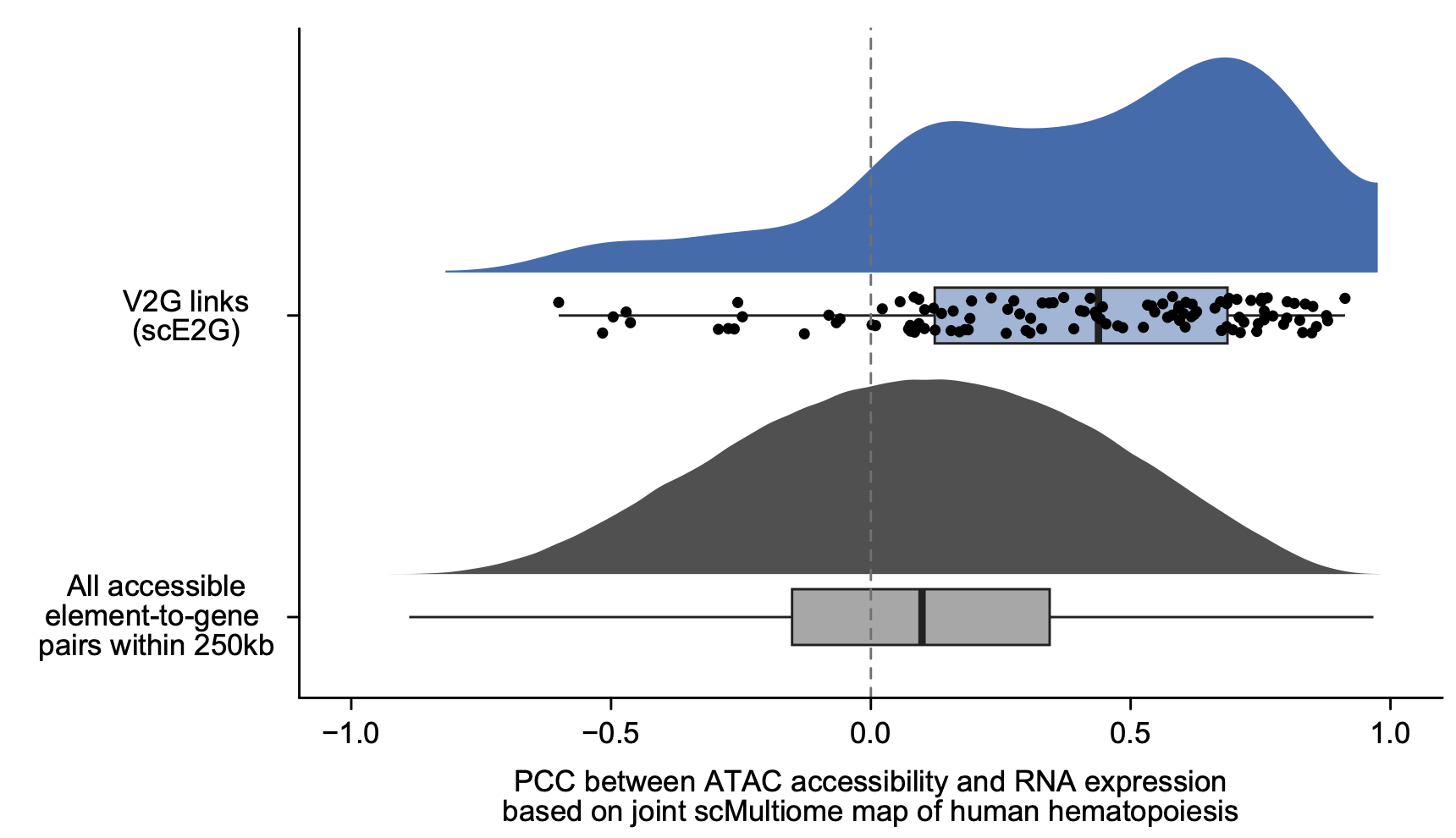

**SUPPLEMENTARY ACKNOWLEDGMENTS/FUNDING (TOPMed)**

Molecular data for the Trans-Omics in Precision Medicine (TOPMed) program was supported by the National Heart, Lung and Blood Institute (NHLBI). See the TOPMed Omics Support Table below for study specific omics support information. Core support including centralized genomic read mapping and genotype calling, along with variant quality metrics and filtering were provided by the TOPMed Informatics Research Center (3R01HL-117626-02S1; contract HHSN268201800002I). Core support including phenotype harmonization, data management, sample-identity QC, and general program coordination were provided by the TOPMed Data Coordinating Center (R01HL-120393; U01HL-120393; contract HHSN268201800001I). We gratefully acknowledge the studies and participants who provided biological samples and data for TOPMed.

| **TOPMed Accession #** | **TOPMed Project** | **Omics Center** | **Omics Support** | **Omics Type** |
| --- | --- | --- | --- | --- |
| [**phs000956**](https://www.ncbi.nlm.nih.gov/projects/gap/cgi-bin/study.cgi?study_id=phs000956) | Amish | Broad Institute Genomics Platform | 3R01HL121007-01S1 | WGS |
| [**phs001211**](https://www.ncbi.nlm.nih.gov/projects/gap/cgi-bin/study.cgi?study_id=phs001211) | VTE | Baylor College of Medicine Human Genome Sequencing Center | 3U54HG003273-12S2 / HHSN268201500015C | WGS |
| [**phs001644**](https://www.ncbi.nlm.nih.gov/projects/gap/cgi-bin/study.cgi?study_id=phs001644) | BioMe | Baylor College of Medicine Human Genome Sequencing Center | HHSN268201600033I | WGS |
| [**phs001644**](https://www.ncbi.nlm.nih.gov/projects/gap/cgi-bin/study.cgi?study_id=phs001644) | BioMe | McDonnell Genome Institute | HHSN268201600037I | WGS |
| [**phs001599**](https://www.ncbi.nlm.nih.gov/projects/gap/cgi-bin/study.cgi?study_id=phs001599) | Boston-Brazil_SCD | Baylor College of Medicine Human Genome Sequencing Center | HHSN268201500015C | WGS |
| [**phs001599**](https://www.ncbi.nlm.nih.gov/projects/gap/cgi-bin/study.cgi?study_id=phs001599) | Boston-Brazil_SCD | Baylor College of Medicine Human Genome Sequencing Center | HHSN268201600033I | WGS |
| [**phs001599**](https://www.ncbi.nlm.nih.gov/projects/gap/cgi-bin/study.cgi?study_id=phs001599) | Boston-Brazil_SCD | Baylor College of Medicine Human Genome Sequencing Center | HHSN268201600033I | WGS |
| [**phs001612**](https://www.ncbi.nlm.nih.gov/projects/gap/cgi-bin/study.cgi?study_id=phs001612) | CARDIA | Baylor College of Medicine Human Genome Sequencing Center | HHSN268201600033I | WGS |
| [**phs001368**](https://www.ncbi.nlm.nih.gov/projects/gap/cgi-bin/study.cgi?study_id=phs001368) | CHS | Baylor College of Medicine Human Genome Sequencing Center | HHSN268201600033I | WGS |
| [**phs001368**](https://www.ncbi.nlm.nih.gov/projects/gap/cgi-bin/study.cgi?study_id=phs001368) | CHS | Broad Institute Genomics Platform | HHSN268201600034I | WGS |
| [**phs000951**](https://www.ncbi.nlm.nih.gov/projects/gap/cgi-bin/study.cgi?study_id=phs000951) | COPD | Northwest Genomics Center | 3R01HL089856-08S1 | WGS |
| [**phs000951**](https://www.ncbi.nlm.nih.gov/projects/gap/cgi-bin/study.cgi?study_id=phs000951) | COPD | Broad Institute Genomics Platform | HHSN268201500014C | WGS |
| [**phs000951**](https://www.ncbi.nlm.nih.gov/projects/gap/cgi-bin/study.cgi?study_id=phs000951) | COPD | Broad Institute Genomics Platform | HHSN268201500014C | WGS |
| [**phs000974**](https://www.ncbi.nlm.nih.gov/projects/gap/cgi-bin/study.cgi?study_id=phs000974) | FHS | Broad Institute Genomics Platform | HHSN268201600034I | WGS |
| [**phs000974**](https://www.ncbi.nlm.nih.gov/projects/gap/cgi-bin/study.cgi?study_id=phs000974) | FHS | Broad Institute Genomics Platform | 3U54HG003067-12S2 | WGS |
| [**phs001218**](https://www.ncbi.nlm.nih.gov/projects/gap/cgi-bin/study.cgi?study_id=phs001218) | GeneSTAR | Psomagen | 3R01HL112064-04S1 | WGS |
| [**phs001218**](https://www.ncbi.nlm.nih.gov/projects/gap/cgi-bin/study.cgi?study_id=phs001218) | GeneSTAR | Illumina | R01HL112064 | WGS |
| [**phs001395**](https://www.ncbi.nlm.nih.gov/projects/gap/cgi-bin/study.cgi?study_id=phs001395) | HCHS_SOL | Baylor College of Medicine Human Genome Sequencing Center | HHSN268201600033I | WGS |
| [**phs000964**](https://www.ncbi.nlm.nih.gov/projects/gap/cgi-bin/study.cgi?study_id=phs000964) | JHS | Northwest Genomics Center | HHSN268201100037C | WGS |
| [**phs001416**](https://www.ncbi.nlm.nih.gov/projects/gap/cgi-bin/study.cgi?study_id=phs001416) | MESA | Broad Institute Genomics Platform | 3U54HG003067-13S1 | WGS |
| [**phs001466**](https://www.ncbi.nlm.nih.gov/projects/gap/cgi-bin/study.cgi?study_id=phs001466) | PharmHU | Baylor College of Medicine Human Genome Sequencing Center | HHSN268201500015C | WGS |
| [**phs001468**](https://www.ncbi.nlm.nih.gov/projects/gap/cgi-bin/study.cgi?study_id=phs001468) | REDS-III_Brazil | Baylor College of Medicine Human Genome Sequencing Center | HHSN268201500015C | WGS |
| [**phs001468**](https://www.ncbi.nlm.nih.gov/projects/gap/cgi-bin/study.cgi?study_id=phs001468) | REDS-III_Brazil | Baylor College of Medicine Human Genome Sequencing Center | HHSN268201600033I | WGS |
| phs001215 | SAFS | Illumina | 3R01HL113323-03S1 | WGS |
| phs001215 | SAFS | Illumina | R01HL113322 | WGS |
| [**phs001237**](https://www.ncbi.nlm.nih.gov/projects/gap/cgi-bin/study.cgi?study_id=phs001237) | WHI | Broad Institute Genomics Platform | HHSN268201500014C | WGS |

**NHLBI TOPMed: Genetics of Cardiometabolic Health in the Amish (Amish)**

The TOPMed component of the Amish Research Program was supported by NIH grants R01 HL121007, U01 HL072515, and R01 AG18728.

**NHLBI TOPMed: Atherosclerosis Risk in Communities Study VTE cohort (ARIC)**

The Atherosclerosis Risk in Communities study has been funded in whole or in part with Federal funds from the National Heart, Lung, and Blood Institute, National Institutes of Health, Department of Health and Human Services under Contract nos. (75N92022D00001, 75N92022D00002, 75N92022D00003, 75N92022D00004, 75N92022D00005). The authors thank the staff and participants of the ARIC study for their important contributions.

**NHLBI TOPMed: Mount Sinai BioMe Biobank (BioMe)**

The Mount Sinai BioMe Biobank has been supported by The Andrea and Charles Bronfman Philanthropies and in part by Federal funds from the NHLBI and NHGRI (U01HG00638001; U01HG007417; X01HL134588). We thank all participants in the Mount Sinai Biobank. We also thank all our recruiters who have assisted and continue to assist in data collection and management and are grateful for the computational resources and staff expertise provided by Scientific Computing at the Icahn School of Medicine at Mount Sinai.

**NHLBI TOPMed: Coronary Artery Risk Development in Young Adults (CARDIA)**

The Coronary Artery Risk Development in Young Adults Study (CARDIA) is conducted and supported by the National Heart, Lung, and Blood Institute (NHLBI) in collaboration with the University of Alabama at Birmingham (HHSN268201800005I & HHSN268201800007I), Northwestern University (HHSN268201800003I), University of Minnesota (HHSN268201800006I), and Kaiser Foundation Research Institute (HHSN268201800004I). CARDIA was also partially supported by the Intramural Research Program of the National Institute on Aging (NIA) and an intra‐agency agreement between NIA and NHLBI (AG0005).

**NHLBI TOPMed: Cardiovascular Health Study (CHS)**

Cardiovascular Health Study: This research was supported by contracts HHSN268201200036C, HHSN268200800007C, HHSN268201800001C, N01HC55222, N01HC85079, N01HC85080, N01HC85081, N01HC85082, N01HC85083, N01HC85086, 75N92021D00006, and grants U01HL080295, U01HL130114, and R01HL172803 from the National Heart, Lung, and Blood Institute (NHLBI), with additional contribution from the National Institute of Neurological Disorders and Stroke (NINDS). Additional support was provided by R01AG023629 from the National Institute on Aging (NIA). A full list of principal CHS investigators and institutions can be found at CHS-NHLBI.org. This manuscript is the result of funding in whole or in part by the National Institutes of Health (NIH). It is subject to the NIH Public Access Policy. Through acceptance of this federal funding, the NIH has been given a right to make this manuscript publicly available in PubMed Central upon the Official Date of Publication, as defined by the NIH. The content is solely the responsibility of the authors and does not necessarily represent the official views of the NIH.

**NHLBI TOPMed: Genetic Epidemiology of COPD Study (COPDGene)**

The COPDGene project described was supported by Award Number U01 HL089897 and Award Number U01 HL089856 from the National Heart, Lung, and Blood Institute. The content is solely the responsibility of the authors and does not necessarily represent the official views of the National Heart, Lung, and Blood Institute or the National Institutes of Health. The COPDGene project is also supported by the COPD Foundation through contributions made to an Industry Advisory Board comprised of AstraZeneca, Boehringer Ingelheim, GlaxoSmithKline, Novartis, Pfizer, Siemens and Sunovion. A full listing of COPDGene investigators can be found at: http://www.copdgene.org/directory

**NHLBI TOPMed: Framingham Heart Study (FHS)**

The Framingham Heart Study (FHS) acknowledges the support of contracts NO1-HC-25195, HHSN268201500001I, 75N92019D00031 and 75N92025D00012 from the National Heart, Lung and Blood Institute, grant supplement R01 HL092577-06S1, and TOPMed X01 HL139389 for this research. We also acknowledge the dedication of the FHS study participants without whom this research would not be possible.

**NHLBI TOPMed: Genetic Studies of Atherosclerosis Risk (GeneSTAR)**

GeneSTAR was supported by the National Institutes of Health/National Heart, Lung, and Blood Institute (U01 HL72518, HL087698, HL112064, HL11006, HL118356) and by a grant from the National Institutes of Health/National Center for Research Resources (M01-RR000052) to the Johns Hopkins General Clinical Research Center. We would like to thank our participants and staff for their valuable contributions.

**NHLBI TOPMed: Hispanic Community Health Study - Study of Latinos (HCHS_SOL)**

The Hispanic Community Health Study/Study of Latinos is a collaborative study supported by contracts from the National Heart, Lung, and Blood Institute (NHLBI) to the University of North Carolina (HHSN268201300001I / N01-HC-65233), University of Miami (HHSN268201300004I / N01-HC-65234), Albert Einstein College of Medicine (HHSN268201300002I / N01-HC-65235), University of Illinois at Chicago – HHSN268201300003I / N01-HC-65236 Northwestern Univ), and San Diego State University (HHSN268201300005I / N01-HC-65237). The following Institutes/Centers/Offices have contributed to the HCHS/SOL through a transfer of funds to the NHLBI: National Institute on Minority Health and Health Disparities, National Institute on Deafness and Other Communication Disorders, National Institute of Dental and Craniofacial Research, National Institute of Diabetes and Digestive and Kidney Diseases, National Institute of Neurological Disorders and Stroke, NIH Institution-Office of Dietary Supplements.

**NHLBI TOPMed: Jackson Heart Study (JHS)**

The Jackson Heart Study is supported by Contracts 75N92025D00036, 75N92025D00037, 75N92025D00038, 75N92025D00039, 75N92025D00040, and 75N92025D00041 from the National Heart, Lung, and Blood Institute (NHLBI) with additional support from the National Institute on Minority Health and Health Disparities (NIMHD). This manuscript has been reviewed by JHS for scientific content. The views expressed in this manuscript are those of the authors and do not necessarily represent the views of the National Heart, Lung, and Blood Institute; the National Institute of Minority Health and Health Disparities (NIMHD); the National Institutes of Health; or the U.S. Department of Health and Human Services. The Institutional Review Boards at Jackson State University, Tougaloo College, and the University of Mississippi Medical Center approved the original study protocol, and all participants provided written informed consent. Ongoing IRB review for study activities is through the University of Mississippi Medical Center and Wake Forest University Health Sciences.

**NHLBI TOPMed: Multi-Ethnic Study of Atherosclerosis (MESA)**

Whole genome sequencing (WGS) for the Trans-Omics in Precision Medicine (TOPMed) program was supported by the National Heart, Lung and Blood Institute (NHLBI). WGS for “NHLBI TOPMed: Multi-Ethnic Study of Atherosclerosis (MESA)” (phs001416.v1.p1) was performed at the Broad Institute of MIT and Harvard (3U54HG003067-13S1). Centralized read mapping and genotype calling, along with variant quality metrics and filtering were provided by the TOPMed Informatics Research Center (3R01HL-117626-02S1). Phenotype harmonization, data management, sample-identity QC, and general study coordination, were provided by the TOPMed Data Coordinating Center (3R01HL-120393-02S1). The Multi-Ethnic Study of Atherosclerosis (MESA) projects are conducted and supported by the National Heart, Lung, and Blood Institute (NHLBI) in collaboration with MESA investigators. Support for MESA is provided by contracts 75N92025D00022, 75N92020D00001, HHSN268201500003I, N01-HC-95159, 75N92025D00026, 75N92020D00005, N01-HC-95160, 75N92020D00002, N01-HC-95161, 75N92025D00024, 75N92020D00003, N01-HC-95162, 75N92025D00027, 75N92020D00006, N01-HC-95163, 75N92025D00025, 75N92020D00004, N01-HC-95164, 75N92025D00028, 75N92020D00007, N01-HC-95165, N01-HC-95166, N01-HC-95167, N01-HC-95168, N01-HC-95169, UL1-TR-000040, UL1-TR-001079, UL1-TR-001420, UL1TR001881, and R01HL105756.  The authors thank the MESA participants and the MESA investigators and staff for their valuable contributions.  A full list of participating MESA investigators and institutions can be found at [http://www.mesa-nhlbi.org](https://can01.safelinks.protection.outlook.com/?url=http%3A%2F%2Fwww.mesa-nhlbi.org%2F&data=05%7C02%7CGuillaume.Lettre%40mhi-humangenetics.org%7C343320cdae5c4d8fdfab08df44ed6907%7C1da4e17d69084ba8b67f4f592bed56e4%7C0%7C0%7C639305458609221877%7CUnknown%7CTWFpbGZsb3d8eyJFbXB0eU1hcGkiOnRydWUsIlYiOiIwLjAuMDAwMCIsIlAiOiJXaW4zMiIsIkFOIjoiTWFpbCIsIldUIjoyfQ%3D%3D%7C0%7C%7C%7C&sdata=zyFSR9Bt42%2BJDljruldxm656F88ECsS2XbGQOttWVCI%3D&reserved=0)

**NHLBI TOPMed: San Antonio Family Study**

Collection of the San Antonio Family Study data was supported in part by National Institutes of Health (NIH) grants R01 HL045522, MH078143, MH078111 and MH083824; and whole genome sequencing of SAFS subjects was supported by U01 DK085524 and R01 HL113323. We are very grateful to the participants of the San Antonio Family Study for their continued involvement in our research programs.

**NHLBI TOPMed: Women's Health Initiative (WHI)**

The WHI program is funded by the National Heart, Lung, and Blood Institute, National Institutes of Health, U.S. Department of Health and Human Services through contracts 75N92021D00001, 75N92021D00002, 75N92021D00003, 75N92021D00004, 75N92021D00005.
